# Genetic clustering links birth weight-associated loci to distinct childhood growth patterns and later-life cardiometabolic diseases

**DOI:** 10.64898/2026.12.07.26369818

**Authors:** Shuhe Li, Nicolas Fragoso-Bargas, Jingxue Feng, Bhargav G. Naveen, Annika Jaitner, Marc Vaudel, Katherine S. Ruth, Robin N. Beaumont, Jian-Rong He, Stefan Johansson, Xiu Qiu, Rachel M. Freathy

## Abstract

Lower birth weight is associated with shorter height and higher cardiometabolic risk in adulthood. These associations are partly explained by pleiotropic effects of genetic variants, but to date, the extent of such pleiotropy and the implicated biological pathways remain unclear. To address this gap, we applied Bayesian non-negative matrix factorisation to soft-cluster 213 birth weight-associated genetic variants across 29 anthropometric and metabolic phenotypes. Cluster-partitioned polygenic scores were tested for associations with weight, height and BMI (0-14yrs) in five birth cohorts of European (N= 57,459) and East Asian (N= 82,728) ancestries using individual-level or GWAS summary data. We also tested associations of top-weighted cluster variants with adult coronary artery disease (CAD), chronic kidney disease and ischemic stroke using GWAS summary statistics. We identified five novel clusters of variants associated with higher birth weight, suggestive of biological mechanisms characterised by: (1) higher beta-cell function, (2) lower sex hormone-binding globulin (SHBG), (3) higher fasting glucose, (4) higher placental weight, and (5) higher adult height. Clusters (2), (4) and (5) were strongly associated with greater height and weight postnatally but with temporally distinct patterns. The remaining clusters showed weak or no associations with postnatal anthropometrics. Cluster (3) associated with a higher risk of CAD and ischemic stroke, while clusters (1), (4) and (5) associated with lower risk of these outcomes. These findings partition birth weight genetic loci into biologically meaningful mechanisms with distinct postnatal growth patterns and later-life consequences.

## Introduction

Birth weight is a key measurement of fetal growth and is associated with various health outcomes in later life. There is robust epidemiologic evidence for the associations between lower birth weight and increased rates of type 2 diabetes (T2D), coronary heart disease (CHD), stroke and hypertension in adulthood^1^. Likewise, growth patterns in infancy and childhood have also been linked to later-life cardiometabolic outcomes ^2, 3, 4^. Evidence from longitudinal birth cohorts suggests that, compared with healthy controls, individuals who develop CHD or T2D are more likely to be of a small body size at birth and infancy but experience accelerated weight and body mass index (BMI) gain in childhood, while individuals who develop stroke are more likely to demonstrate persistent slow linear growth from birth, in infancy and throughout childhood ^5, 6^. In addition, persistent high BMI from early childhood to adolescence has been associated with increased cumulative cardiovascular disease risk load in adulthood ^7^. Taking these observations together, a life-course perspective linking birth weight to distinct postnatal growth patterns and adult risk profiles may improve our understanding of the pathophysiology of noncommunicable diseases.

Birth weight provides an important marker for early-life development, reflecting the culmination of fetal growth, which is impacted both by genes and the intrauterine environment. The underlying genetic architecture of birth weight is highly heterogeneous, comprising direct fetal genetic effects as well as indirect maternal genetic effects mediated through the intrauterine environment. Recent genome-wide association studies (GWAS) have successfully identified variants at more than two hundred loci associated with birth weight ^8, 9, 10^ and have begun to examine the biological pathways through which they act. For example, a small number of fetal risk loci implicated in pancreatic beta-cell function and body fat distribution have been shown to link lower birth weight with higher T2D risk, including *CDKAL1*, *HHEX*, *ADCY5*, and *IRS1*^11^. Their effects on birth weight likely reflect the role of fetal insulin as a crucial intrauterine growth factor, which accounts for approximately half of human birth weight variation ^12^. Importantly, genetic variants implicated in beta cell function can have different effects on birth weight depending on whether they are present in the fetus or the mother: fetal alleles that reduce insulin secretion may limit fetal growth, whereas maternal alleles that reduce insulin secretion result in raised maternal glucose levels and thereby increase fetal insulin-mediated growth ^9, 13^.

Besides beta cell function and glycaemic traits, analyses of birth weight-associated loci have highlighted genetic links with several other traits including adult blood pressure, adult height, and placental weight ^8, 9, 14^. Analyses of birth length vs. ponderal index (birth weight / length^3^, a measure of relative weight for length at birth) have implicated non-skeletal as opposed to skeletal growth pathways at a small number of birth weight-associated loci ^8^, while analyses of genetic loci implicated in adult adiposity have shown varied results, indicating both shared and distinct genetic effects between birth and adulthood ^15^. While these GWAS findings reveal substantial underlying heterogeneity of birth weight genetics, the biological pathways through which most loci act have not been elucidated, and the downstream consequences of these distinct pathways for childhood growth and later health remain unknown. It is possible that an infant born small due to impaired fetal insulin secretion will exhibit a different postnatal growth trajectory and subsequent cardiometabolic risks compared with an infant born small due to poor placental function, for example. A comprehensive understanding of the genetic contributions to birth weight and their consequences for childhood growth and later disease may illuminate such differential risk profiles.

One approach to dissecting the genetic heterogeneity underlying a trait is genetic clustering. Previous research has successfully utilised genetic clustering to disentangle the complexity of heterogeneous diseases such as type 2 diabetes ^16, 17, 18, 19^ and gestational diabetes ^20^. This approach groups genetic variants that share similar patterns of association across a wide range of traits, effectively partitioning a group of genetic signals into distinct biological mechanisms. Udler et al. first applied a soft clustering approach called Bayesian non-negative matrix factorisation (bNMF) to dissect associations from 94 independent T2D loci and 47 related traits ^16^, allowing one variant to impact multiple biological pathways. The approach was later updated with more variants and traits, identifying more granular clusters ^17, 18^. In contrast, Suzuki et al. used a hard clustering approach, which forced each T2D variant to a single cluster, and classified 1,289 T2D significant signals from a multi-ancestral GWAS into distinct mechanistic clusters ^19^. We hypothesised that by implementing proven clustering frameworks for birth weight, we would be able to similarly deconstruct its composite genetic architecture and prospectively link the resulting pathways to later-life consequences.

The aim of this study was therefore to identify clusters of birth weight (BW) variants representing different biological pathways by associating them with anthropometric and metabolic traits selected for their relevance to fetal growth, postnatal body size, adiposity, and metabolic regulation. Since genetic variants associated with birth weight have been identified in GWAS of mostly European ancestry participants, we selected GWAS of metabolic and anthropometric traits also of European-ancestry participants. However, we assumed that the biological pathways represented by the European-derived clusters are sufficiently shared across ancestries, so we tested the downstream cluster-specific associations in studies of European and East Asian ancestry participants. We applied the soft clustering framework bNMF for main genetic clustering results and compared the findings with a hard clustering approach, i.e. K-means clustering. After the novel birth weight clusters were derived, we then generated cluster partitioned polygenic scores (pPS) to test their associations with children’s longitudinal growth measurements and later cardiometabolic outcomes using individual-level data from birth cohorts or summary-level GWAS statistics.

## Results

### Five novel birth weight variant clusters are identified by bNMF

We applied the bNMF clustering algorithm on 213 BW-associated variants (**Supplementary Table 1**) and 29 anthropometric or metabolic traits (**Supplementary Table 2**), aligned to the BW-raising allele (fetal effects). After 1,000 iterations, the plurality suggested that *K*=5 was the optimal number of clusters (550 iterations). We assigned variants and traits to these new clusters by identifying variant–cluster and trait–cluster weights that ranked within the top 5% across all five clusters, which are depicted in **Figure 1**, **Table 1** and **Supplementary Figure 1**. All cluster weights of BW-associated variants and associated traits are shown in **Supplementary Tables 3** and **4**. Associations between summary-level partitioned polygenic scores for each cluster and 29 clustering traits using GWAS summary statistics of European and East Asian ancestry are displayed in **Figure 2** and **Supplementary Table 5**.

In cluster 1, the highest weighted traits included lower fasting glucose levels, lower haemoglobin A1c (HbA1c), and higher Homeostatic Model Assessment of Beta Cell Function (HOMA-B). Six top-weighted genetic loci were included, of which five showed both fetal and maternal BW effects in opposite directions, whereas rs76895963 at *CCND2* showed fetal and maternal BW effects in the same direction. To determine whether a genetic variant’s effect on birth weight was likely fetal or maternal or both, we applied a previously developed method of classification to the 213 BW variants^8^, based on comparing weighted-linear model estimates of conditional maternal/fetal effects^9^ (see **Methods**). This cluster was named the “higher beta-cell function” cluster, as we suspected that it reflects enhanced fetal insulin-mediated growth based on the top-weighted traits and variants. The nearest genes to these SNPs are related to glucose sensing and insulin secretion (*G6PC2* and *ADCY5-*rs11708067) ^21, 22^, beta cell apoptosis (*GLIS3*) ^23^, and proinsulin synthesis (*CDKAL1*) ^24^. The *CCND2* rs76895963-G allele was associated with lower risk of T2D, higher insulin secretion, higher adult height, and greater BMI ^25^. *LINC00261* variant rs1203876 is strongly correlated with rs6113722 (r^2^=0.67 in Europeans), which has been shown to associate with fasting glucose ^26^. We further confirmed that the summary-level pPS for this cluster was strongly associated with lower fasting glucose (*β*=-0.034, P<1.0×10^-300^; *β*=-0.019, P=1.3×10^-20^), lower T2D risk (*β*=-0.064, P=3.5×10^-236^; *β*=-0.103, P=3.8×10^-159^), and lower HbA1c (*β*=-0.014, P=2.6 ×10^-92^; *β*=-0.026, P=3.4×10^-25^) in European and East Asian ancestries, respectively.

Cluster 2 was solely represented by decreased sex hormone-binding globulin (SHBG) level, thereby named as the “lower SHBG” cluster. In this cluster, 2 strongly weighted SNPs both displayed fetal-only BW effects. rs4511593 (mapped to *TNFSF12*) lies 80kb distal to the *SHBG* gene and was reported as a strong signal for circulating SHBG levels ^27^. rs78378222 is a non-coding variant in the 3′-untranslated region (UTR) of *TP53,* which has been found significantly associated with overall cancer susceptibility^28^. The summary-level pPS for this cluster was strongly associated with lower SHBG levels (*β*= -0.136, P<1.0×10^-300^), lower systolic blood pressure (*β*= -0.264, P=2.7×10^-26^) and pulse pressure (*β*= -0.187, P=4.8×10^-26^) in European ancestry, whereas the key SNP rs4511593 was not associated with SHBG in East Asian ancestry (*β*=0.009, P=0.77; rs78378222 is monomorphic in East Asians).

Contrary to cluster 1, the highly weighted traits aligned to the BW-increasing alleles in cluster 3 were associated with higher fasting glucose, higher T2D risk, lower HOMA-B and higher HbA1c; therefore, we labelled this cluster as the “higher fasting glucose” cluster. Five genetic loci were included in this cluster, of which three signals at the *TCF7L2*, *MTNR1B* and *YKT6* loci showed maternal-only BW effects, rs13266210 at *ANK1* was a fetal-only BW variant, and rs56252704 at *KL* belonged to the unclassified category. *TCF7L2* is a well-known T2D susceptibility gene^29^, while the common risk variant rs10830963 in *MTNR1B* is widely associated with higher fasting glucose and impaired early insulin response ^30^. The *YKT6* variant rs917793 is strongly correlated with rs1799884 at the *GCK* locus (r^2^=1 in Europeans), which associates strongly with fasting glucose^31^. *ANK1* may be linked with skeletal muscle glucose uptake and peripheral insulin resistance^32^. Additionally, we validated that the summary-level pPS of this cluster was associated with higher T2D risk (*β*= 0.120, P<1.0×10^-300^; *β*=0.065, P=3.3×10^-64^), higher fasting glucose (*β*=0.040, P<1.0×10^-300^; *β*=0.020, P=9.6×10^-22^), and higher HbA1c (*β*=0.015, P=1.6×10^-100^; *β*=0.023, P=3.2×10^-19^) in European and East Asian ancestries, respectively.

In cluster 4 (“higher placental weight” cluster), traits related to birth anthropometrics such as higher placental weight, higher birth head circumference, higher ponderal index and birth length were strongly weighted. Twenty BW-associated variants were highly weighted, of which 6 SNPs demonstrated fetal-only BW effects (*LINC00880, ADRB1, ISPD, LOC646736, SOS2, MAFB*), 6 SNPs showed both fetal and maternal effects in the same direction (*ESR1, EPAS1, FURIN, PLCE1, TET2, ADCY5*-rs9851257), 4 SNPs displayed fetal and maternal effects in opposite directions (*ADCY5*-rs11708067, *CDKAL1, HHEX, CENPW*), and 4 SNPs were unclassified (*LOC339593, SLC45A4, NT5C2, ZBTB7B*). *EPAS1* (also known as HIF-2α) plays a key role in trophoblast differentiation and supports proper placentation under hypoxic early pregnancy conditions^33^. Dysregulated *ESR1* may lead to poor decidualisation of the maternal endometrium and subsequently compromised placentation in severe preeclampsia^34^. We confirmed that the summary-level pPS of this cluster was linked with lower T2D risk (*β*=-0.025, P=2.3×10^-169^; *β*=-0.028, P=3.2×10^-52^), higher placental weight (*β*=0.031, P=2.3×10^-112^; *β*=0.025, P=1.2×10^-65^), and higher birth length (*β*=0.033, P=1.3×10^-69^; *β*=0.019, P=2.4×10^-53^) in European and East Asian ancestries, respectively.

Cluster 5 was predominantly represented by adult anthropometric traits such as higher adult height, higher female hip circumference, and higher male waist circumference; thus, it was referred to as the “higher adult height” cluster. A total of 21 loci were included, comprising 8 variants with fetal-only BW effects mapping to 7 loci (*GDF5, CDK6, LCORL-* rs1472852*, LCORL-* rs4144829*, CHCHD7, CABLES1, PTCH1, KLHL29*), 8 variants with fetal and maternal BW effects in the same direction (*HHIP, HMGA2, CCND2, HMGA1, AMZ1, L3MBTL3, IGF2BP3, PAPPA2*), 4 unclassified loci (*HIST1H2BE, ADGRG6, ATAD5, PML*) and 1 locus with maternal-only effect (*ZBTB38*). Several of the loci in this cluster are implicated in skeletal growth. For example, *GDF5* is a key risk locus for osteoarthritis (OA) and plays a major role in skeletal development and cartilage homeostasis^35, 36^. *HHIP* and *PTCH1* are implicated in the Hedgehog signalling pathway identified in early height GWAS, regulating growth-plate chondrocyte regulation and endochondral ossification^37, 38^. Loss-of-function *PAPPA2* mutations cause short stature via reduced free IGF-1 bioavailability^39^. The summary-level pPS of this cluster was associated with higher adult height (*β*=0.052, P<1.0×10^-300^), higher female hip and waist circumference (*β*=0.015 to 0.029, P<=3.0×10^-91^) in European ancestry. The cluster pPS was also linked with adult height (*β*=0.026, P=7.9×10^-290^), birth length (*β*=0.023, P=6.6×10^-55^), and hip circumference (*β*=0.016, P=2.7×10^-27^) in East Asian ancestry.

**Table 1:** Overview of the birth weight genetic clusters. Key variants (labelled by their nearest genes) and traits were chosen at the top 5% across all variant–cluster and trait–cluster weights separately.

| **Cluster (no. of variants)** | **Key top-weighted traits** | **Key top-weighted loci** | **Suspected predominant mechanism** | **Fetal or maternal BW effects** |
|---|---|---|---|---|
| **Higher beta-cell function (6)** | Fasting glucose (-), HBA1c (-), HOMA-B (+) | *G6PC2, ADCY5-*rs11708067*, GLIS3, CDKAL1, LINC00261, CCND2* | Fetal insulin-mediated growth | Predominantly fetal effects, with maternal effect in opposite direction |
| **Lower SHBG (2)** | SHBG (-) | *TNFSF12/SHBG, TP53* | Metabolic/hormonal maturation | Fetal-only effect |
| **Higher fasting glucose (5)** | Fasting glucose (+), T2D risk (+), HOMA-B (-), HBA1c (+) | *TCF7L2, MTNR1B, YKT6, ANK1, KL* | Intrauterine environmental effect (maternal glucose transfer for fetal insulin-mediated growth) | Predominantly maternal-only effect |
| **Higher Placental Weight (20)** | Placental weight (+), birth head circumference (+), ponderal index (+), birth length (+) | *LINC00880, ADCY5-*rs11708067*, ESR1, ADRB1, LOC339593, EPAS1, SLC45A4, CDKAL1, ISPD, FURIN, PLCE1, LOC646736, HHEX, CENPW, SOS2, MAFB, TET2, NT5C2, ADCY5-*rs9851257*, ZBTB7B* | Fetal growth driven by placental size and nutrient exchange efficiency | Predominantly fetal-only or fetal and maternal effects in the same direction |
| **Higher Adult Height (21)** | Adult height (+), hip circumference female (+), waist circumference male (+) | *GDF5, ZBTB38, HIST1H2BE, ADGRG6, HHIP, ATAD5, CDK6, LCORL-*rs1472852*, HMGA2, CCND2, LCORL-*rs4144829*, CHCHD7, CABLES1, HMGA1, AMZ1, L3MBTL3, PML, IGF2BP3, PTCH1, PAPPA2, KLHL29* | Skeletal growth and body size development from birth through puberty | Predominantly fetal-only or fetal and maternal effects in the same direction |

**Figure 1.**
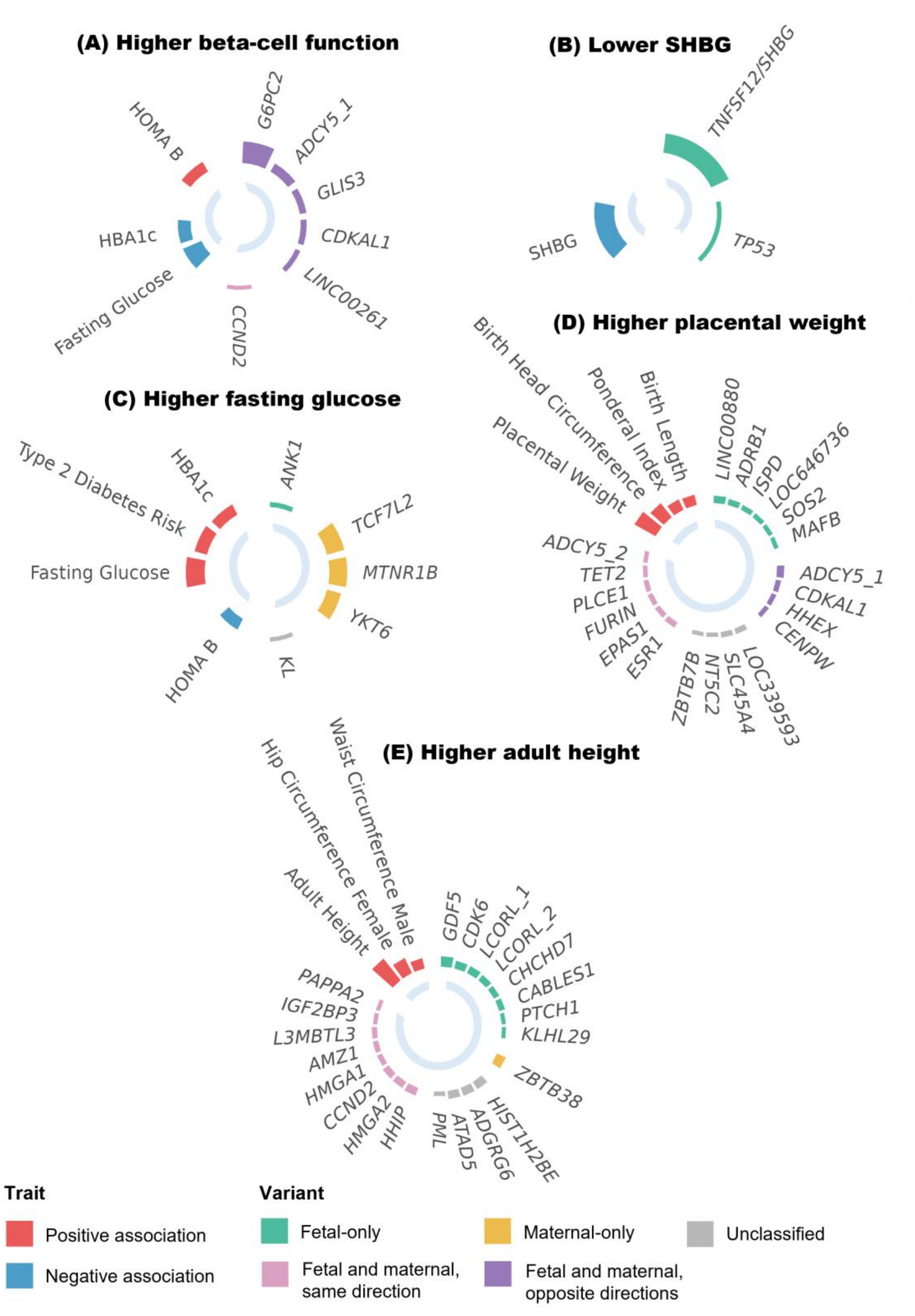
Top weighted traits and variants in five novel birth weight clusters. Traits are displayed in red (positive association) or blue bars (negative association). Variants are labelled by their nearest genes, and annotated based on their birth weight effects: fetal-only, maternal-only, fetal and maternal effects (either in the same or opposite directions) and unclassified SNPs. The height of each bar within each cluster indicates the relative cluster weight.

**Figure 2.**
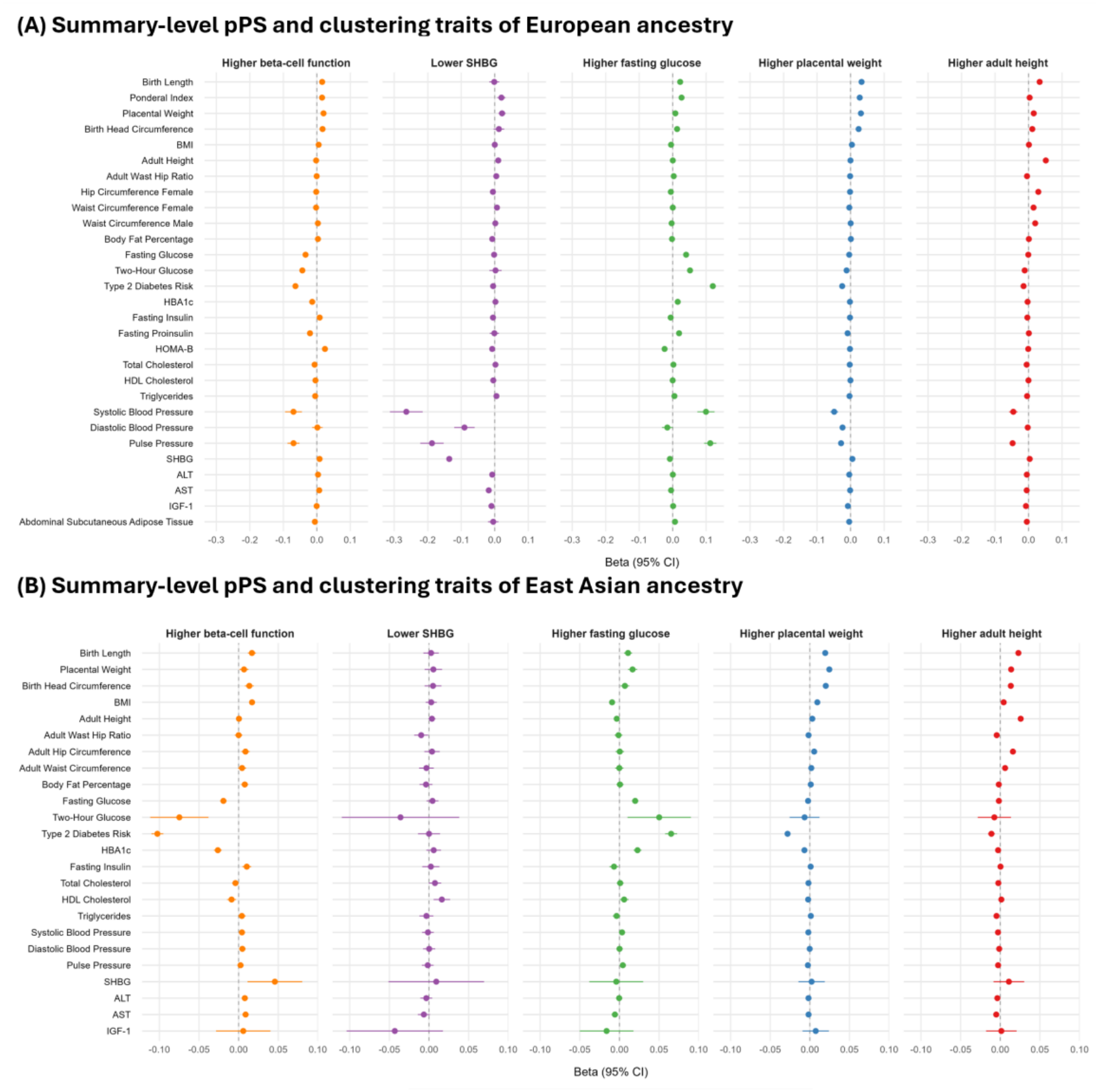
Forest plot shows summary-level partitioned polygenic scores (pPS) of birth weight clusters and clustering traits of European (A) and East Asian ancestries (B). Each dot shows the estimated association (β) between a cluster pPS and the indicated trait by meta-analysing estimates of cluster variants using GWAS summary statistics. Error bars show 95% confidence intervals.

We also applied K-means clustering on the original standardised matrix and visualised the relative contribution and directionality of each trait using cluster centroids (**Supplementary Figure 2, Supplementary Table 6**). At K=4, the identified clusters showed high consistency with the bNMF results, revealing pathways associated with higher fasting glucose, lower fasting glucose (higher beta cell function), higher adult height, and higher placental weight. However, at K=5, K-means clustering diverged and split a new cluster related to both placental weight and adult height, while SHBG did not have enough contribution to form a cluster in the hard partitioning framework.

Overall, K-means clustering broadly reproduced the major biological pathways identified by bNMF, supporting the concordance of the clustering structures. We conducted the downstream analysis based on the bNMF findings, because its soft-clustering approach better accommodated the pleiotropic BW variants and provided quantitative variant weights for each cluster.

### Birth weight clusters are related to distinct fetal and postnatal growth patterns until age 14 years

To examine the association between each BW cluster and childhood anthropometric measures from birth to postnatally, we generated partitioned polygenic scores (pPS) for each cluster. Such scores were constructed from individual-level data based on the cluster weights from the 5% of SNPs with the highest variant-cluster weights across five clusters (i.e. 54 variant–cluster assignments from 213 variants × 5 clusters). We then conducted analyses from birth to age 14 years in four birth cohorts: the Exeter Family Study of Childhood Health (EFSOCH) study (N=615), the UK Millennium Cohort Study (MCS) (N=5,665), the Norwegian Mother, Father and Child Cohort Study (MoBa) (N=51,179), and the Born in Guangzhou Cohort Study (BIGCS) (N=2,993) (**Supplementary Table 7**). The descriptive statistics of the eligible children in each cohort are shown in **Supplementary Table 8**. In addition, we calculated the summary-level pPS (see **Methods**) for each cluster using publicly available GWAS summary statistics of anthropometrics from the Japan Environment and Children’s Study (JECS) (N=79,735). The associations between the pPS for each BW cluster and anthropometric outcomes are summarised in **Supplementary Tables 9-13**, and are illustrated in **Figure 3**.

#### Neonatal anthropometrics

All five clusters were positively associated with birth weight in at least one cohort (*β*= 0.010 to 0.121 SD change in birth weight per 1SD higher pPS, P<0.05). However, some associations did not reach nominal significance, including the higher beta-cell function and lower SHBG clusters in MCS, and the higher beta-cell function, lower SHBG and higher fasting glucose clusters in BIGCS. All clusters except the lower SHBG cluster were positively associated with birth length in at least one cohort (*β*=0.010 to 0.084 SD change in birth length per 1SD higher pPS, P<0.05). The higher adult height cluster was the only pPS associated with birth length in all cohorts examined (P<0.02), excluding MCS in which birth length was not available.

Analysis of pPS associations with more detailed neonatal anthropometric traits in EFSOCH showed consistently positive association estimates across the clusters. Although most had wide confidence intervals including the null in this small sample (N=167 to 615), we observed strong evidence that the higher beta-cell function and higher placental weight clusters were associated with higher birth head circumference (P=7.6×10^-3^, P=6.3×10^-3^, respectively). In addition, the higher placental weight cluster was associated with greater sum of skinfold thicknesses (*β*= 0.108, P=5.4×10^-3^) (**Supplementary Figure 3**).

Moreover, we aimed to further disentangle the relative fetal and maternal contributions to birth weight, including both fetal and maternal cluster pPS in linear regression models with birth weight as the outcome variable in mother-child duos of the three European cohorts. In MoBa, only the fetal pPS for the higher placental weight and higher adult height clusters were strongly associated with birth weight after adjusting for the respective maternal pPS (*β*=0.112, P=1.8 ×10^-119^; *β*=0.053, P=1.4×10^-27^, respectively), while the maternal pPS, rather than the fetal pPS, for the higher fasting glucose cluster was related to birth weight (*β*=0.047, P=7.5×10^-22^; *β*=0.004, P=0.40, respectively) (**Supplementary Table 14, Supplementary Figure 4**). Notably, the fetal and maternal pPS for the higher beta-cell function cluster demonstrated opposite effects on birth weight: the fetal pPS was positively related to birth weight, whereas the maternal pPS was negatively associated with birth weight (*β*=0.057, P=3.1×10^-32^; *β*=-0.049, P=6.9× 10^-24^, respectively). The fetal pPS for the lower SHBG cluster showed evidence of association with birth weight in MoBa after adjusting for maternal pPS (*β*=0.011, P=0.02). Overall, these observed pPS associations with birth weight were consistent with the fetal/maternal effect classifications of the predominant top-weighted SNPs in each cluster.

#### Postnatal anthropometrics

The higher beta-cell function cluster demonstrated a marked attenuation of its association with weight after birth, showing smaller associations with weight and BMI from approximately 6 weeks to 1 month onwards that persisted through later childhood in the largest cohorts. In MoBa, we observed some evidence of association between the cluster pPS and higher weight (*β*= 0.011 to 0.017, P<0.03) and higher BMI (*β*= 0.013 to 0.021, P<0.04) at several time points between 6 weeks and 8 years. In JECS, this cluster was positively associated with height (*β*=0.006 to 0.008, P<0.03) between 1 month and 6 months, and BMI (*β*=0.007 to 0.015, P<0.04) at several time points between 1 month and 4 years.

The lower SHBG cluster was positively associated with postnatal anthropometrics before, but not after age 3 years in European cohorts. For example, in MoBa, the lower SHBG cluster pPS showed peak associations with body weight between age 6 weeks and 16 months (*β*= 0.014 to 0.020, P<0.004) and BMI between age 3 months and 16 months (*β*= 0.016 to 0.022, P<0.002), but the effects rapidly declined to the null after age 2 years. In contrast, the lower SHBG cluster showed weaker and less consistent associations with early growth in East Asian cohorts, as its summary-level pPS previously demonstrated no association with SHBG in East Asian ancestry. In JECS, the other SNP in this cluster (rs4511593, *TNFSF12/SHBG*) was positively associated with height at 1 month and 3 years (*β*=0.017 to 0.018, P<0.006), but the same SNP was negatively associated with BMI at age 1 year in BIGCS (*β*= -0.042, P=0.045).

The higher fasting glucose cluster showed a rapid decline in its association with anthropometric traits after birth, with effects approaching null by 6 weeks of age across cohorts. In MoBa, the higher fasting glucose cluster was only associated with postnatal anthropometric traits at age 6 weeks (*β*= 0.015 to 0.018, P<0.009). In JECS, this cluster was only weakly linked to height and BMI at age 1 month (*β*=0.006 to 0.007, P<0.03) and thereafter remained undetectable.

The higher placental weight cluster was associated with postnatal anthropometrics only in the larger cohorts. Notably, in MoBa, the higher placental weight cluster was associated with higher weight from age 6 weeks to 8 years (*β*= 0.018 to 0.040, P<0.002), higher height between age 6 weeks and 8 months (*β*= 0.016 to 0.027, P<0.002), and greater BMI from age 6 weeks to 8 years (*β*= 0.013 to 0.040, P<0.02). In JECS, this cluster was positively related to height (*β*=0.005 to 0.013, P<0.001) and BMI (*β*=0.007 to 0.019, P<0.001) from age 1 month to 4 years.

The higher adult height cluster consistently showed positive associations with postnatal anthropometrics in all of the European and East Asian cohorts tested. These were larger in magnitude for height than for BMI. For example, in MoBa, we observed strong associations between the cluster pPS and body weight (*β*= 0.066 to 0.092, P<=2.7×10^-22^), height (*β*= 0.081 to 0.111, P<=3.5×10^-43^), and BMI (*β*= 0.021 to 0.037, P<=7.9×10^-4^) from age 6 weeks to 8 years.

Additionally, several sensitivity analyses were performed. The analyses using unweighted cluster pPS further validated similar patterns of association with weights, heights, and BMIs across five clusters in four individual-level cohorts (**Supplementary Tables 9-12 B, Supplementary Figure 5**). When utilising more lenient thresholds for variant inclusion in each cluster pPS (i.e. top 10% represented by 107 variant–cluster assignments, and top 20% represented by 213 variant–cluster assignments) and testing their associations with children’s anthropometrics, the trends for the higher beta-cell function, lower SHBG and higher fasting glucose clusters remained consistent, while the higher placental weight and higher adult height cluster pPS showed greater effects on postnatal anthropometrics than the corresponding pPS using the top 5% cluster variants in MoBa (**Supplementary Table 15, Supplementary Figure 6**). In sex-specific analyses, we did not detect significant sex differences between these clusters and postnatal growth measurements in four individual-level cohorts, except that the lower SHBG cluster pPS was related to a slightly earlier peak in weight and BMI among males (age 3-8 months) than females (age 8-16 months) observed in MoBa (**Supplementary Tables 9-12 C-D, Supplementary Figures 7-10**).

**Figure 3.**
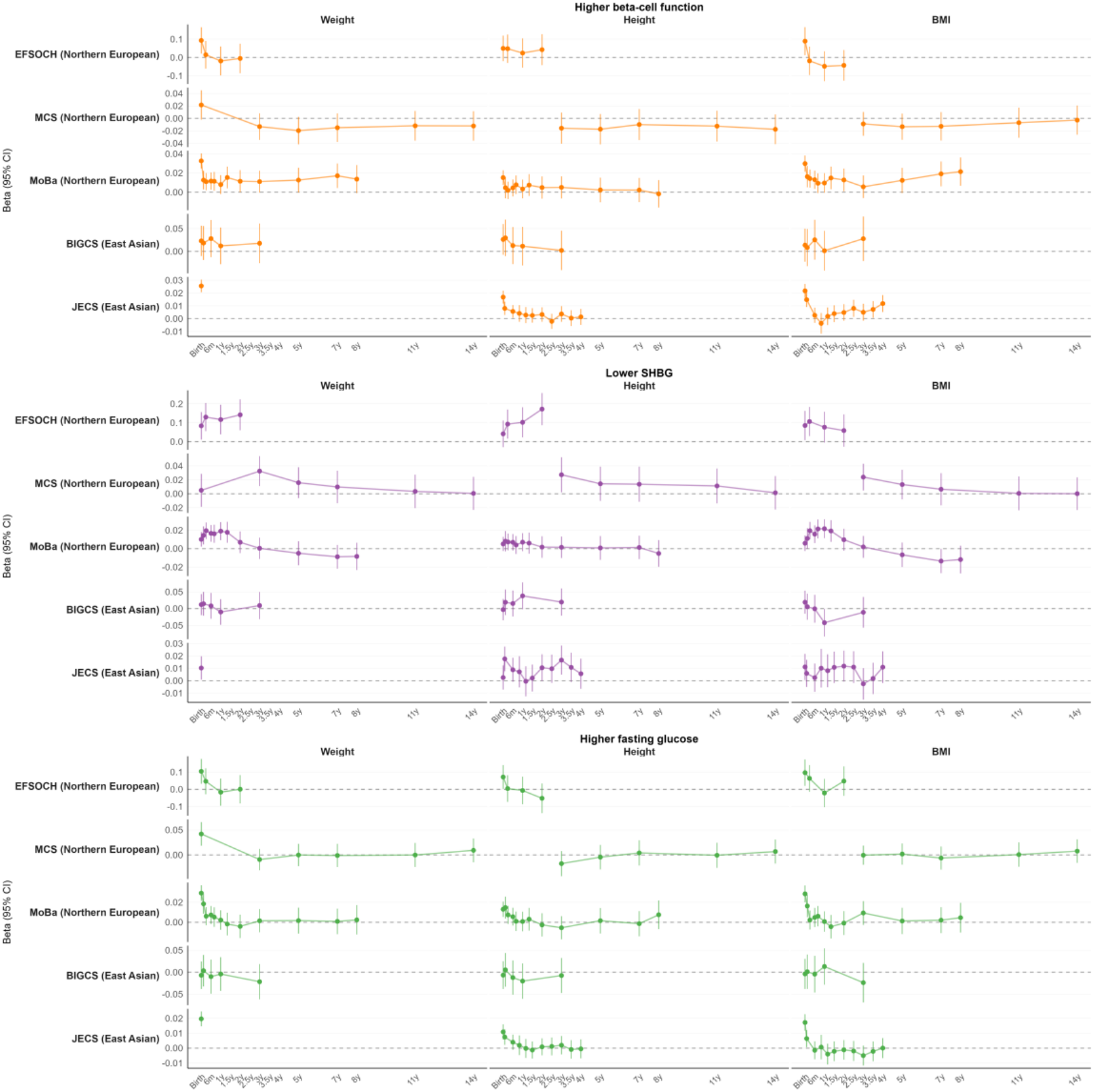
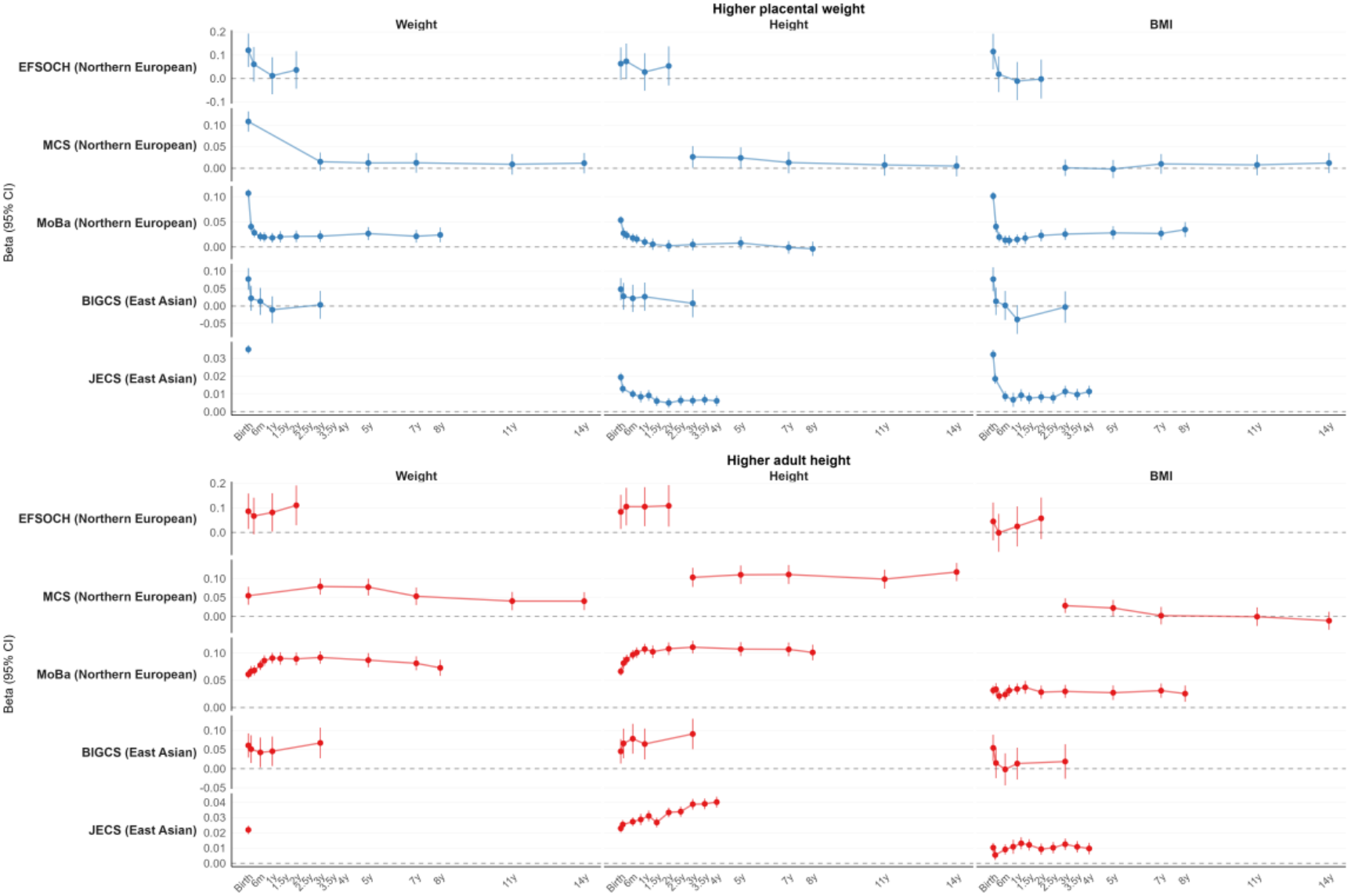
Associations between partitioned polygenic scores (pPS) for birth weight clusters and anthropometric measurements (weight, height, BMI) in five birth cohorts of European and East Asian ancestries. Results are shown for EFSOCH (age 0-2 years), MCS (age 0-14 years), MoBa (age 0-8 years), BIGCS (age 0-3 years) and JECS (age 0-4 years), with y-axis maximum value varying by cohort. For all cohorts except JECS, individual-level pPS were calculated, and linear regression models between pPS and anthropometrics were adjusted for sex, age at measurement, batch information (if applicable) and the first 5 children’s ancestry principal components. Each dot represents 1SD change in the outcome per 1SD higher pPS, and error bars represent the 95% confidence intervals (CI). For JECS, summary-level pPS were calculated, and each dot and error bar represents the coefficient and 95% confidence interval (CI) from meta-analyses of GWAS summary statistics.

### Birth weight clusters are not related to late puberty height growth after age 14 years

We further examined the associations between summary-level pPS for BW clusters and three phenotypes of longitudinal puberty height growth, and three additional phenotypes (size, timing, intensity) derived from the Super-Imposition by Translation and Rotation (SITAR) longitudinal models, using GWAS summary statistics from the EGG consortium^40^. The higher adult height cluster was strongly related to the take-off phase of the puberty growth spurt (*β*=0.036, P=7.0 ×10^-56^) and total puberty growth (*β*=0.021, P=1.3×10^-9^), but not with late puberty growth, defined as height gains between age 14 and 18 years (*β*=0.003, P=0.45). Other clusters showed no evidence of a relationship with puberty height growth. Additionally, the adult height cluster was associated with increased size and intensity (*β*=0.044, P=2.0×10^-30^; *β*=0.003, P=4.3×10^-6^, respectively), whereas the higher fasting glucose cluster was related to an earlier timing into growth spurt (*β*=-0.010, P=0.007) (**Supplementary Figure 11, Supplementary Table 16**).

### Birth weight clusters are associated with different cardiometabolic outcomes

We investigated the association between summary-level pPS for BW clusters and selected cardiometabolic diseases of European or East Asian ancestries, which were not included in the original cluster matrix. We observed that the higher beta-cell function (Odds ratio [OR] = 0.993, P=0.012), higher adult height (OR = 0.992, P=1.2×10^-10^) and higher placental weight clusters (OR = 0.994, P=6.4×10^-7^) were associated with lower risks of coronary artery disease (CAD), whereas the higher fasting glucose cluster was associated with a higher CAD risk in European ancestry (OR = 1.013, P=3.3×10^-6^). We observed similar associations in East Asian ancestry: the higher placental weight and higher adult height clusters were related to lower risks (OR=0.988, P=4.2×10^-5^; OR=0.992, P=0.026), while the higher fasting glucose cluster was related to a greater risk of CAD (OR=1.014, P=0.033). Additionally, the higher placental weight cluster was associated with a lower risk of chronic kidney disease in European ancestry (OR = 0.994, P=9.4×10^-3^).

We observed that higher beta-cell function (OR = 0.991, P=0.017), higher adult height (OR = 0.995, P=8.1×10^-3^) and higher placental weight clusters (OR = 0.996, P=0.035) were associated with lower risks of ischemic stroke, while the higher fasting glucose cluster was linked to a greater risk of ischemic stroke in European ancestry (OR = 1.013, P=2.5×10^-3^). No strong associations were detected for East Asian ancestry (**Figure 4, Supplementary Table 17**).

**Figure 4.**
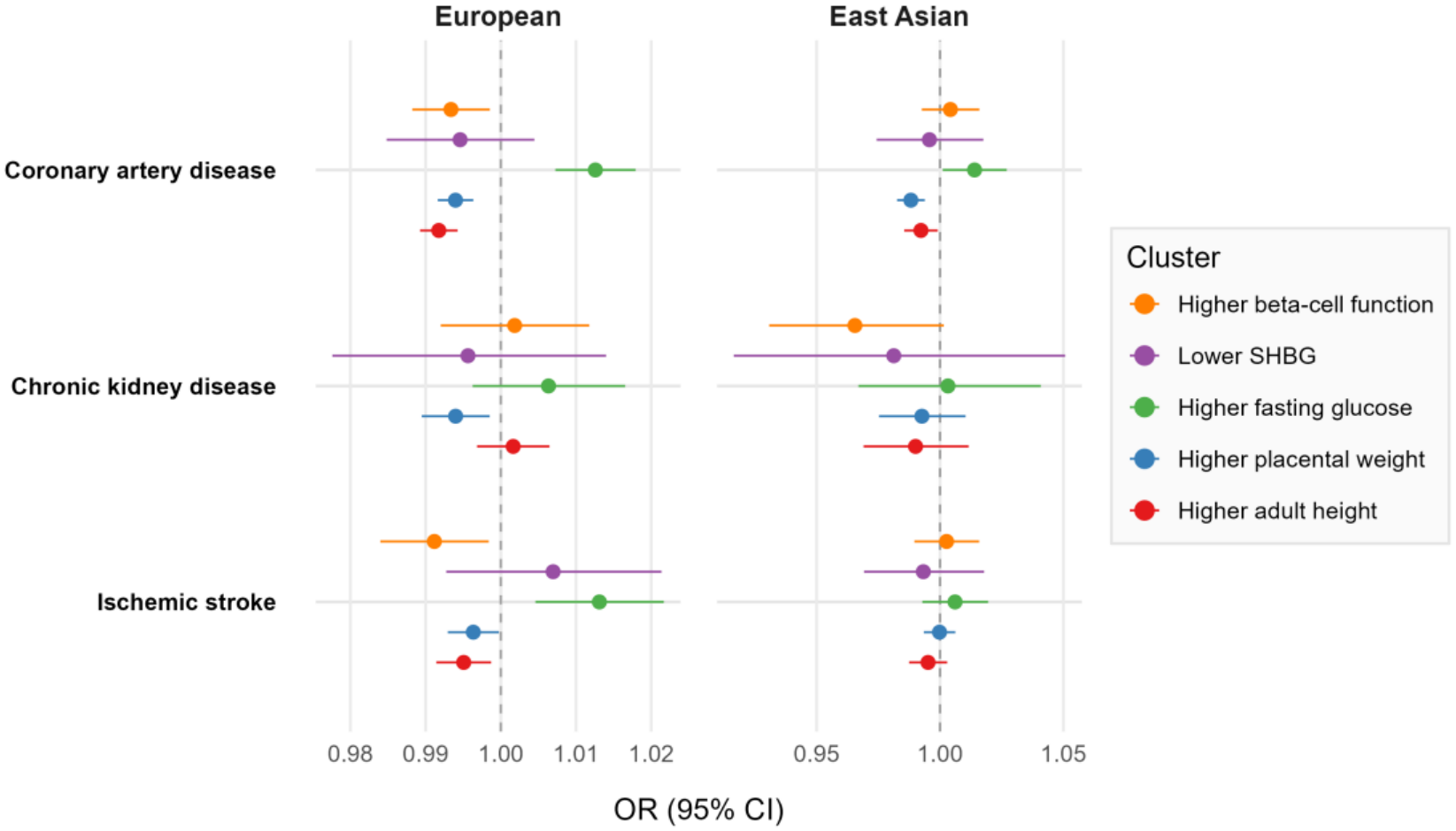
Associations between summary-level partitioned polygenic scores (pPS) for birth weight clusters and cardiometabolic diseases of European and East Asian ancestries. Each dot shows the odds ratio (OR) between a cluster pPS and the indicated outcome by meta-analysing estimates of cluster variants using GWAS summary statistics. Error bars show 95% confidence intervals.

### The early-growth patterns of the lower SHBG cluster are not recapitulated by adult sex hormone genetic scores

Given the relatively consistent associations of the lower-SHBG pPS with greater early postnatal growth across the cohorts, we further investigated whether this cluster reflected SHBG-related biology and performed additional follow-up analyses using published sex hormone GWAS^41^. We found that summary-level pPS of the BW lower-SHBG cluster was associated with lower SHBG (*β*= -0.072 to -0.057, P<1.0×10^-300^ for female, male or sex-combined), lower total testosterone (*β*= -0.116 to -0.019, P<=8.0×10^-11^ for female, male or sex-combined), higher bioavailable testosterone (*β*=0.022 to 0.050, P<= 2.3×10^-12^ for female, male or sex-combined), and lower estradiol (*β*=-0.003, P=1.9×10^-4^; GWAS only available for male) (**Supplementary Figure 12, Supplementary Table 18A**).

To investigate whether the associations of the lower SHBG pPS with postnatal anthropometrics might be driven by differences in SHBG or testosterone levels, we calculated polygenic scores (PS) for SHBG and testosterone using lead SNPs from studies of adults, as described by Ruth et al.^41^ and tested them for association with postnatal growth anthropometrics in European cohorts. The PS included the cis-*SHBG* variants (2 SNPs in the *SHBG* gene), an adult female SHBG PS (306 SNPs), a male SHBG PS (286 SNPs), a stringent sex-combined SHBG PS including only the most strongly associated SNPs (P<= 1×10^-25^; 126 SNPs), an adult female testosterone PS (194 SNPs) and a male testosterone PS (80 SNPs). To increase statistical power, we then pooled the estimates from the above adult female and male SHBG/testosterone PS to obtain respective sex-combined estimates, using inverse-variance weighted fixed-effect meta-analysis. For the cis-*SHBG* PS, one SNP (rs1799941) was in linkage disequilibrium with the top SNP in the BW lower-SHBG cluster (rs4511593; r^2^=0.443)(**Supplementary Figure 12**). The cis-*SHBG* PS showed weak association with postnatal growth: higher weight (*β*=0.119 to 0.175, P<0.05) and BMI (*β*=0.124 to 0.178, P<=0.05) through age 2 years in EFSOCH, higher weight, height and BMI at age 3 in MCS (*β*=0.035 to 0.055, P<0.02), and higher BMI at age 8 months in MoBa (*β*=0.014, P=0.007). However, neither the sex-combined SHBG/testosterone estimates nor stringent SHBG PS showed anthropometric associations that were consistent with those observed for the BW lower-SHBG cluster pPS, with estimates generally close to null across childhood (**Supplementary Figure 13, Supplementary Table 18B-D**).

## Discussion

Utilising the largest birth weight GWAS available^8^, we dissected the underlying associated genetic variation into component pathways and prospectively linked those pathways with children’s postnatal growth and later-life health. Five novel clusters were identified indicating distinct, biologically meaningful pathways. Two clusters relating to higher beta-cell function and higher fasting glucose showed little evidence of sustained associations with postnatal anthropometric childhood growth. In contrast, the lower-SHBG cluster was associated with early childhood growth in European cohorts, whereas the higher placental weight and higher adult height clusters showed persistent associations with growth throughout childhood across European and East Asian cohorts. Additionally, the higher fasting glucose cluster was associated with a higher cardiometabolic risk in adulthood, while three other clusters showed associations in the opposite direction.

Previous GWAS have reported the directionally opposing effects of insulin secretion and fasting glucose variants in the fetus and mother, using either the structural equation model^9^ or haplotype-specific polygenic risk scores^8^ to partition the fetal- and maternal genetic effects. Similarly, our clustering analysis also identified two clusters representing the opposing effects of higher fetal beta-cell function versus the indirect effects from higher maternal fasting glucose, which showed little evidence of associations with postnatal growth measurements in most cohorts. However, in the largest cohorts such as MoBa and JECS, the higher beta-cell function cluster was related to a slightly higher BMI after age 3 years but lower risks of CAD and ischemic stroke in later life.

These findings are in accordance with the fetal insulin hypothesis^11^, which first proposed that lower birth weight and later disease could be two phenotypes of the same genotype^42^. The mechanism underlying this postnatal BMI association is not clear, but this finding is in line with previous results from MoBa indicating that higher adiposity in infancy and early childhood that later resolves may have beneficial effects on risk for T2D and later metabolic disease^43^. Notably, one key SNP in this cluster, *CCND2*, has been associated with higher insulin secretion, lower T2D risk, and higher BMI^25^. However, removing this SNP did not change the cluster association (**Supplementary Figure 14, Supplementary Table 11E**). Notably, the adjusted fetal and maternal pPS for the higher beta-cell function cluster both displayed strong but opposing associations with birth weight, representing the underlying insulin-glucose pathway with opposite BW effects, depending on whether the genetic effect operates through fetal or maternal genotype.

In contrast, only the maternal pPS for the higher fasting glucose cluster showed a strong effect on birth weight after adjusting for both fetal and maternal pPS, indicating that the cluster is predominantly driven by an indirect maternal effect. In addition, the higher fasting glucose cluster was linked to greater risks of cardiometabolic disorders in adulthood, which could indicate a shared genetic liability between mother and offspring: the alleles that raise glucose levels in the mother may be transmitted to the offspring, thereby increasing the offspring’s later susceptibility to cardiometabolic disease. We suspect that this shared genetic liability is a more likely explanation for the association with later disease than any programming effect of exposure to raised maternal glucose, since the cluster showed no effect on children’s anthropometric traits after age 6 weeks.

We found that the higher placental weight cluster pPS was related to a lower risk of chronic kidney disease. The fetal kidney development process starts at the 9^th^ week of gestation until 36 weeks^44^, and research has shown that abnormal placentation, such as in preeclampsia, could result in kidney injury in the fetus by releasing antiangiogenic factors^45^ and subsequently increase the susceptibility to adult chronic kidney disease. It is possible that the genetic associations we observed are acting on similar pathways.

Our clustering results identified three birth weight genetic clusters consistently associated with postnatal anthropometrics. The higher adult height cluster showed strong associations with weight and height through age 14 years, with greater magnitudes in height, suggesting a skeletal growth-related mechanism. However, the summary-level pPS for this cluster was not related to late puberty height gains after age 14, showing that these signals are predominantly childhood growth-specific and have limited effect on the puberty growth spurt^46^. The higher placental weight cluster showed a marked attenuation of its association with anthropometrics after birth, with its postnatal associations only detectable in the larger cohorts such as MoBa and JECS. Besides, the magnitudes of the cluster associations for weight and BMI were larger than for height, suggesting a mechanism related to adiposity and non-skeletal growth.

Another cluster related to early childhood growth until age 3 was the lower SHBG cluster. This cluster was not reproduced in the K-means clustering, potentially because it was dominated by one cis-*SHBG* variant rather than a group of variants with highly similar trait profiles, which may be less identifiable through a hard clustering algorithm. However, the associations with early childhood growth were strong and reproducible, especially in the European cohorts, suggesting a potentially distinct developmental pathway compared to other clusters. Follow-up analyses indicated that both the summary-level pPS of this cluster and the individual SNPs were all strongly related to sex hormone traits in both sexes (albeit with different magnitudes of effect in males vs. females), including SHBG and total and bioavailable testosterone. However, the adult SHBG and testosterone polygenic scores did not show similar patterns of early postnatal growth compared to this cluster pPS, with estimates generally close to null across childhood. This suggests that the BW lower-SHBG cluster does not simply represent genetically lower levels of adult SHBG in general. However, differences in PS components and weights (fetal birthweight cluster weights vs. adult GWAS estimates), and pleiotropic and developmental effects may contribute to the observed discrepancies. Further work is warranted to validate this cluster using expanded sets of BW variants and traits and understand its mechanism related to childhood growth.

A key strength of this study was the use of established statistical methods to cluster birth weight-associated genetic variants and validation of those clusters using both soft and hard clustering algorithms, suggesting that the majority of birth weight clusters were robustly reproduced across different methods. In addition, the inclusion of East Asian birth cohorts enabled us to assess the cross-ancestry generalisability of cluster-specific associations. We assumed that the biological pathways represented by the European-derived clusters are shared across ancestries, so we tested the cluster-specific pPS in East Asian ancestry cohorts and observed that the polygenic scores of these novel clusters showed broadly consistent associations with longitudinal childhood growth and cardiometabolic outcomes across European and East Asian ancestries, while some differences, particularly for the lower-SHBG cluster, suggest potential ancestry-specific effects.

There are some limitations to this study. First, to gain an overview of the direct and indirect fetal growth pathways, we clustered significant birth weight-related signals from both the fetal and maternal GWAS. We intended to do this because for many loci, it is not possible to say confidently whether they are maternal and/or fetal-acting. While we may not be able to fully disentangle the fetal and maternal contributions, by adjusting for both fetal and maternal cluster pPS in mother-child duos, we have strong evidence that clusters 2, 4 and 5 were mainly driven by fetal effects, whereas cluster 3 was predominantly maternal, and cluster 1 showed opposing BW effects from fetal and maternal sides (with the BW-raising effects in our analyses being fetal). Second, the clustering variants and traits were from GWAS of predominantly European ancestry, thus the lack of representation from other ancestry groups may limit the generalisability of our cluster findings. Nevertheless, we tested the cluster associations with clustering traits and outcomes in East Asian ancestry, and the general association can be translated across ancestries. Larger multi-ancestry GWAS of birth weight will be required to determine the genetic structure of clustering across diverse populations. Third, the potential sample overlap between the GWAS used to identify the clustering variants and those used for downstream analyses may have reduced the independence of the discovery and validation of clustering. For example, EFSOCH was included in the maternal GWAS of offspring birth weight^8^ as well as our downstream analyses of postnatal growth. However, the bias is likely small as EFSOCH represented only a small proportion of the original GWAS sample (855/270,002, 0.3%). Fourth, we labelled each cluster based on the key phenotypes rather than the exact proof of biological mechanism. For instance, the polygenic scores of adult SHBG or testosterone levels did not show similar associations with postnatal growth compared to the lower-SHBG BW cluster, so we cannot rule out that the cluster is tagging other biological mechanisms than those related to sex hormones. Another limitation is that the clusters were defined primarily using genetic associations with postnatal anthropometric and adult metabolic traits. The resulting cluster structure may therefore preferentially reflect postnatal biological pathways. In future, clustering based on a larger set of traits, including more traits measured during fetal development or pregnancy, could potentially identify more granular cluster patterns.

In conclusion, clustering of birth weight-associated genetic variants has successfully identified distinct, biologically plausible pathways that show different associations with postnatal growth patterns until puberty and with subsequent cardiometabolic outcomes in adulthood. These findings highlight the heterogeneous mechanisms underlying fetal growth and suggest that different birth weight genetic pathways may have different implications for later-life health. Improving our understanding of these pathways could help to detect children at elevated cardiometabolic risk earlier in life and inform a more precise prevention strategy.

## Methods

### Variant selection

The overall workflow is illustrated in **Supplementary Figure 15**. We utilised a comprehensive set of 268 birth weight (BW)-associated genetic variants from the largest GWAS meta-analysis to date of European ancestry^8^, comprising 189 genome-wide significant SNPs identified only in the fetal GWAS of own birth weight, 70 SNPs identified only in the maternal GWAS of offspring birth weight, and 9 SNPs identified in both the fetal and maternal GWAS.

We included loci identified from the primary GWAS meta-analysis and excluded secondary signals from approximate conditional and joint analysis (N=18 for P > 5×10^-8^ in both primary fetal and maternal analyses), were multi-allelic (N=3), or were represented in less than 80% of trait GWAS selected for the cluster analysis (N=4, see below). The resulting set of variants was subjected to stringent linkage disequilibrium (LD) pruning at r^2^ < 0.1 using the LDlinkR package ^47^: the variant with the higher P value in the fetal GWAS was removed from each correlated pair (N = 30). A finalised list of 213 variants was included for clustering. (**Supplementary Table 1**)

### Weighted linear model classification

To estimate the conditional fetal and maternal effects of each variant on birth weight, we first estimated the overlap between the maternal and fetal GWAS of birth weight ^8^ using LDSC v1.0.1^48^, and then used the resulting intercept in a weighted linear model (WLM) ^9^ applied to the summary statistics from the BW GWAS.

We then classified all BW loci into five categories using the WLM estimates, as previously described by Warrington et al. ^9^. The categories included: (i) Fetal-only effect, defined as the 95% confidence interval (CI) of the fetal effect estimate not overlapping with zero or the 95% CI of the maternal effect estimate, and the 95% CI of the maternal effect estimate overlapping with zero. (ii) Maternal-only effect, defined as the 95% CI of the maternal effect estimate not overlapping with zero or the 95% CI of the fetal effect estimate, and the 95% CI of the fetal effect estimate overlapping with zero. (iii) Fetal and maternal effects in the same direction, defined as both of the 95% CI of the fetal and maternal effect estimate not overlapping with zero, and their effects in the same direction. (iv) Fetal and maternal effects in the opposite direction, defined as both of the 95% CI of the fetal and maternal effect estimate not overlapping with zero, and their effects in opposite directions. (v) Unclassified SNPs that do not fall into the above categories, defined as the 95% CI of the fetal or maternal effect estimate overlapping with zero and their effects overlapping with each other. (**Supplementary Table 1**)

### Trait selection

We first obtained publicly available European ancestry GWAS summary statistics for 33 traits, comprising glycaemic and insulin-related traits, birth anthropometric traits such as birth length and placental weight, anthropometric measurements in adulthood such as height, BMI, hip and waist circumferences, adult systolic, diastolic and pulse blood pressure, adult adiposity features including body fat percentage, abdominal subcutaneous and visceral adipose tissue, adult circulating lipid profiles and other serum biomarkers such as total cholesterol, triglycerides, and sex hormone-binding globulin (SHBG). Traits were ranked by their maximum absolute Z-score, calculated as *β*/*SE*, where *β* denotes the linear-regression effect estimate for continuous traits or the log-odds ratio for binary traits (see below). To reduce redundancy, we excluded traits whose Z-scores were highly correlated with those of a higher-ranked trait (N= 3 for absolute Pearson correlation coefficient > 0.85). We also removed traits for which the minimum P-value across the final variant set did not pass the Bonferroni correction for 213 variants (N= 1 for minimum P-value> 0.00023). A total of 29 traits were finally retained to form the variant-trait association matrix for clustering (**Supplementary Table 2**).

### Variant-trait association matrix

For selected variants (N=213) and traits (N=29), we generated a Z-score matrix using *β* and *SE* from trait GWAS summary statistics and aligned them to the BW-increasing (fetal effect) alleles. If standard errors of the trait GWAS were not provided, we instead computed the Z-scores from the two-sided P-values using the inverse cumulative distribution function of the normal distribution:

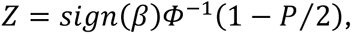

where *Φ*^−1^ is the quantile function of the standard normal distribution. To avoid excessively large Z-scores due to extremely small P-values (<10^-16^), we applied the asymptotic approximation for Z-score calculation:

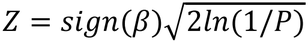

If *β* and *SE* were missing for a specific SNP, the Z-score was imputed with the median Z-score for the corresponding trait. Following the method of Kim et al. ^17^, to account for sample size differences across traits, each Z-score was rescaled for comparability with the formula below:

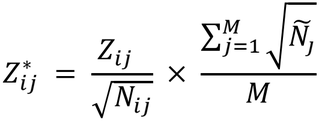

where *Z_ij_* and *N_ij_* are the raw Z-score and sample size for variant *i* in trait *j*, *Ñ_j_* is the median *N_ij_* across all variants in trait *j*, and *M* is the total number of traits. A non-negative matrix was also generated based on the original standardised matrix by concatenating two *N* × *M* matrices (*N* and *M* are the number of variants and traits, respectively), *Z*^+^and *Z*^−^. In *Z*^+^ each entry is 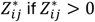 and 0 otherwise; in *Z*^−^ each entry is 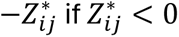 and 0 otherwise.

### Clustering algorithms

The main clustering approach we used was Bayesian non-negative matrix factorisation (bNMF), as described by Udler et al ^16^. To summarise, bNMF approximates the non-negative matrix *X* (*N* × 2*M*) as matrices *W* (*N* × *K*) and *H* (*K* × 2*M*) with an optimal rank *K*, where the optimal *K* is decided by the balance between an error measure ‖*X* − *WH*‖^2^ and a penalty of model complexity using a half-normal prior corresponding to L2 regularisation. We ran the bNMF algorithm for 1,000 iterations with a maximum number of *K* set to 20 and tolerance set to 10^-6^, and the plurality of all iterations was chosen for the final number of clusters. The clustering simultaneously outputs cluster-specific weights for each variant and trait, which represent their contributions to the latent patterns underlying the variant–trait association matrix^49^.

To further validate the consistency of our identified clusters, we conducted K-means clustering using the kmeans function from the R package stats with the Hartigan–Wong algorithm ^50^. Unlike soft clustering algorithms such as bNMF, K-means clustering is a hard clustering algorithm which forces each variant into a single cluster and can accept negative Z-scores as input. Therefore, we employed the original standardised Z-score matrix (*N* × *M*) for K-means clustering. The resulting cluster centroids, representing the average trait profile for each cluster, were extracted to characterise the trait-specific enrichment of each group.

### Associations between partitioned polygenic scores and postnatal outcomes

To define a set of variants used for calculating cluster-partitioned polygenic scores (pPS), we ranked all variant–cluster weights across the five clusters and retained variant–cluster assignments within the top 5% of the overall weight distribution (54 variant–cluster assignments from 213 variants × 5 clusters). We used this stringent threshold to focus the pPS on variants with the strongest contributions to the inferred cluster patterns, and to limit diffuse contributions from low-weight variant-cluster assignments that could reduce biological distinction between pPS. Therefore, a variant can contribute to more than one pPS with different cluster-specific weights. We then calculated pPS by extracting these SNPs within each cluster and tested their associations with birth and postnatal anthropometric traits (i) using individual-level data from four birth cohorts, and (ii) using summary statistics from GWAS. We additionally generated summary-level pPS for each cluster and estimated their associations with adult cardiometabolic diseases using further summary statistics. Details of all outcome datasets are summarised in **Supplementary Table 7**.

#### (i) Analyses of individual-level data

To investigate the associations between pPS and children’s anthropometric measurements at birth and postnatally, we utilised individual-level data from four independent cohorts: the Exeter Family Study of Childhood Health (EFSOCH) study ^51^, the UK Millennium Cohort Study (MCS) ^52^, the Norwegian Mother, Father and Child Cohort Study (MoBa) ^53^, and the Born in Guangzhou Cohort Study (BIGCS) ^54^. We computed the individual-level weighted pPS in these cohorts by multiplying each variant’s cluster weight by its genotype dosage and adding the weighted dosages of each group of SNPs for each individual. The allelic dosages of SNPs were aligned to the fetal BW-increasing alleles. The formula is listed below:

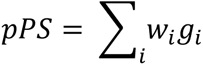

Where *w_i_* is each SNP’s cluster weight generated by the bNMF clustering algorithm, and *g_i_* is the dosage of the fetal BW-raising allele of the SNP i. All outcome variables and pPS for BW clusters were first standardised to Z-scores. Linear regression analyses between each cluster’s pPS and children’s anthropometric traits were performed, adjusted for age (gestational age for measurements at birth), fetal sex, the first 5 children’s ancestry principal components (PCs) and genotyping batch information, if applicable.

Several sensitivity analyses were performed. To further examine the relative contribution of direct fetal and indirect maternal genetic effects from the clusters, we computed the fetal and maternal cluster pPS for mother-child duos in EFSOCH, MCS and MoBa. We then conducted conditional maternal-fetal genetic association analysis on birth weight by adjusting for both fetal and maternal respective cluster pPS, also including fetal sex, gestational age, batch information (if applicable), and the first 5 ancestral PCs in the mothers and children as covariates. Second, unweighted cluster pPS, calculated as the sum of effect-allele dosages across variants with equal weights of 1, were used to test the impact of cluster weights on the associations with children’s growth patterns across different clusters. Additionally, we utilised more lenient thresholds for variant inclusion in each cluster (i.e. top 10% represented by 107 variant–cluster assignments, and top 20% represented by 213 variant–cluster assignments), calculated the weighted cluster pPS as in the main analysis, and tested whether the associations with children’s anthropometrics in the largest individual-level cohort, MoBa, remain stable. Sex-specific analyses were separately conducted in female and male participants in four individual-level cohorts to examine potential sex differences in these clusters. Effect sizes between pPS and outcomes are provided for a 1SD change per SD increase in partitioned polygenic scores (SD defined within each cohort).

##### EFSOCH

The EFSOCH study is a prospective cohort of 1,017 families recruited from a postcode-defined area in central Exeter (2000-2004). Women of white British ethnicity and their partners with a singleton, non-diabetic pregnancy were eligible. Fasting blood samples and anthropometric measurements were obtained from both parents at the 28^th^ week of pregnancy. Written parental consent was provided prior to sample collection, and ethical approval was obtained from the local review committee. For neonates, their DNA samples were obtained from cord blood at birth. Genotyping was performed using the Illumina Infinium HumanCoreExome-24 array, and the genotypes were imputed to the Haplotype Reference Consortium HRC v1.1 reference panel after quality control (minor allele frequency [MAF] > 1%, Hardy-Weinberg [HW] P > 1 × 10^−6^, sex mismatch, kinship errors and 4.56 SD from the cluster mean of any sub-population cluster), described in detail previously ^55^.

In this study, we analysed children’s anthropometric outcomes at birth and body weights, heights and BMIs from age 12 weeks to 2 years. A flowchart showing the exclusions made to form the sample of eligible participants is displayed in **Supplementary Figure 16**.

##### MCS

The MCS study is a longitudinal, multidisciplinary, observational study consisting of 18,827 children born throughout the UK (2000-2002). Eligible children who were alive and living in the UK at age 9 months were identified by government child benefit records. Informed consent was obtained from parents and children themselves after ethical approval from an NHS Research Ethnics Committee. Cohort members were first surveyed at 9 months and followed up at ages 3, 5, 7, 11 and 14 years. A rich range of information was collected, including repeated anthropometric measurements (weight and height), pregnancy complications, infant development and puberty. Additionally, a DNA bank was created from the MCS saliva samples, including 9,259 children (4,630 males and 4,629 females)^56^. Genotyping was conducted using the Illumina Infinium Global Screening Arrays-24 v1.0, and the genotype calls were quality controlled (missing proportion < 20%, HW P-value > 2.5 × 10^−8^, 1000 Genomes GBR [British in England and Scotland] population, no heterozygosity, duplicity and relatedness) and imputed to Haplotype Reference Consortium v1.1 ^57^.

In this study, we utilised children’s birth weights, body weights, heights and BMIs from age 3 years to 14 years. A flowchart showing the exclusions made to form the sample of eligible participants is displayed in **Supplementary Figure 17**.

##### MoBa

MoBa is a large pregnancy cohort with a trio design, which recruited more than 114,000 children, 95,000 mothers and 75,000 fathers in Norway (1999 – 2008). All pregnant women with the ability to read Norwegian were eligible for participation. For children, cord blood was collected after birth for DNA sequencing. Children’s anthropometric measurements were taken at birth in hospitals and at age 6 weeks, 3, 6 and 8 months, and 1, 1.5, 2, 3, 5, 7 and 8 years old during routine visits in the primary health care system ^58^. Genotyping was performed in seven different batches on several Illumina platforms over 4 years. The genotype calls were quality controlled by excluding variants with low genotyping quality (call rate < 98%, HW P-value < 1 × 10^−6^) and samples with call rate < 98%, non-Norwegian ancestry or excess heterozygosity (>4SD), and were imputed to Haplotype Reference Consortium v1.1 ^58^.

In this cohort, we utilised children’s weights, heights and BMIs from birth to age 8 years as described in more detail previously^43, 59^. Individuals with outlying anthropometric measurements or polygenic scores (values beyond +/-3.5SD) were not excluded, but these values were replaced with missing values (NA). A flowchart showing the exclusions made to form the sample of eligible participants is displayed in **Supplementary Figure 18**.

##### BIGCS

The BIGCS cohort is a large-scale, prospective observational study established in 2012 in Guangzhou, Southern China. Pregnant Chinese women who reside in Guangzhou and attend Guangzhou Women and Children’s Medical Centre (GWCMC) for antenatal care in early pregnancy (<20 weeks of gestation) were eligible for recruitment. For cohort children, neonatal information such as birth weight and length and perinatal outcomes were obtained. Cord blood samples from infants were collected at birth. Additionally, they were followed up in the GWCMC’s paediatric clinics at age 6 weeks, 6, 12 and 36 months, collecting blood tests, physical measurements and neurobehavioral assessment. The phase I genome study included 4,053 participants (332 trios, 1,406 duos and 245 unrelated individuals) ^60^. Low-coverage whole-genome sequencing (WGS) analysis was performed on the BGISEQ-500 platform. Sample and variant quality control were rigorously conducted (MAF > 1%, HW P-value > 1 × 10^−6^, missing call rate < 1%, no kinship relatedness)^60^.

In this cohort, we utilised children’s birth weights and lengths, body weights, heights and BMIs from age 6 weeks to 3 years. A flowchart showing the exclusions made to form the sample of eligible participants is displayed in **Supplementary Figure 19**.

#### (ii) Analyses of GWAS summary statistics

Furthermore, we generated summary-level pPS using top SNPs within each cluster, and estimated their pooled associations with each trait selected for clustering or outcome of European and East Asian ancestries, using inverse-variance weighted fixed-effects meta-analysis of effect estimates obtained from GWAS summary statistics. Outcomes included: (i) anthropometric traits from the Japan Environment and Children’s Study (JECS), including birth weight, birth length and BMI at birth, body heights and BMIs from age 1 month to 4 years ^61^; (ii) traits related to children’s puberty height growth ^46^, including the take-off phase of the pubertal growth spurt, total and late pubertal growth, and three traits derived from the Super-Imposition by Translation and Rotation (SITAR) longitudinal models; and (iii) cardiometabolic disorders such as coronary artery disease (CAD) ^62^, chronic kidney disease (CKD) ^63^, ischemic stroke ^64^ (**Supplementary Table 7**). The R package metafor was employed. Statistical analyses were conducted in R 4.3.1.

#### Follow-up analyses of sex hormone-related cluster

Following the identification of a novel birth weight cluster characterised by lower SHBG levels, we performed additional post-hoc analyses to explore whether genetic predisposition to sex hormone-related traits showed similar associations with early childhood growth. We first examined the pooled associations between summary-level pPS for the novel lower-SHBG BW cluster (aligned to fetal BW-raising allele) and sex hormone-related traits from published GWAS ^41^, including SHBG (BMI-unadjusted), total and bioavailable testosterone, and estradiol.

We then constructed adult polygenic scores (PS) based on previously reported clusters of sex hormone-associated variants to test their associations with postnatal growth outcomes in birth cohorts of European ancestry (i.e. EFSOCH, MCS, MoBa). Genome-wide significant signals across all sex hormone traits were grouped separately within each sex by hierarchical clustering ^41^. We used these published cluster assignments to create four additional PS comprising biallelic signals on the autosomes only, representing variants with predominant effects on SHBG and secondary effects on total and bioavailable testosterone in men (“male SHBG” cluster, 286 SNPs), variants with predominant effects on total and bioavailable testosterone in men independent of SHBG (“male testosterone” cluster, 80 SNPs), variants with predominant effects on SHBG and secondary effects on total and bioavailable testosterone in women (“female SHBG” cluster, 306 SNPs), and variants with predominant effects on total and bioavailable testosterone in women independent of SHBG (“female testosterone” cluster, 194 SNPs). To aid comparison with the BW lower-SHBG cluster, alleles in each PS were aligned to the hormone-decreasing allele and weighted by the corresponding effect estimates from the sex-specific BMI-unadjusted SHBG or total testosterone GWAS. Thus, a higher PS represent a higher genetic predisposition to lower adult SHBG or total testosterone levels. For each birth cohort, sex-specific PS were calculated separately in female and male individuals using the corresponding female and male variant clusters. Scores were standardised to Z-scores within sex and used in the sex-specific regression analysis. To increase statistical power, sex-combined estimates of SHBG and testosterone were generated by combining estimates from the above male- and female-specific PS, using inverse-variance weighted fixed-effect meta-analysis.

Additionally, we derived a stringent SHBG polygenic score from the sex-combined GWAS by restricting variants to those associated with circulating SHBG at P <= 1×10^-25^ (126 SNPs). We also considered two cis variants at the *SHBG* gene locus in low linkage disequilibrium to examine the potential causal role of circulating SHBG more directly ^41^. For the two above scores, alleles were aligned to the SHBG-lowering direction and weighted by effects from the BMI-unadjusted sex-combined SHBG GWAS. Associations between these scores and anthropometric outcomes were estimated using the same regression models as in the birth weight cluster main analyses, including fetal sex, age, children’s first five ancestral PCs and batch information as covariates. Pairwise LD between SNPs in the BW lower-SHBG cluster and cis *SHBG* variants was also calculated as squared correlation coefficients (r²) using the European population reference panel.

## Acknowledgements and funding

We would like to thank all study participants and their families, as well as the investigators and all research staff who contributed to the following birth cohorts: the Exeter Family Study of Childhood Health (EFSOCH) study, the UK Millennium Cohort Study (MCS), the Norwegian Mother, Father and Child Cohort Study (MoBa), the Born in Guangzhou Cohort Study (BIGCS), and the Japan Environment and Children’s Study (JECS). We acknowledge the investigators and participants of the genome-wide association studies consortia that generated the publicly available summary statistics used in this study, in particular, the JECS investigators for making their summary statistics available pre-publication.

This study was supported by the National Institute for Health and Care Research Exeter Biomedical Research Centre. The views expressed are those of the authors and not necessarily those of the NIHR or the Department of Health and Social Care. This research was funded in part, by the Wellcome Trust [220390/Z/20/Z]. For the purpose of open access, the authors have applied a CC BY public copyright licence to any Author Accepted Manuscript version arising from this submission. S.L., A.J. and R.M.F. were supported by Wellcome Trust grant [220390/Z/20/Z]. K.S.R. was funded by UK Research and Innovation under the UK government’s Horizon Europe funding guarantee [EP/Y031970/1]. This work was also supported by a Royal Society International Exchanges grant [IEC/NSFC/242502]. The funders had no role in the study design, data collection and analysis, interpretation of the data, or preparation of the manuscript.

EFSOCH was supported by South West NHS Research and Development, Exeter NHS Research and Development, the Darlington Trust and the Peninsula National Institute of Health Research (NIHR) Clinical Research Facility at the University of Exeter. The opinions given in this paper do not necessarily represent those of NIHR, the NHS or the Department of Health. Genotyping of the EFSOCH study samples was funded by the Wellcome Trust and Royal Society grant [104150/Z/14/Z].

We thank the Norwegian Institute of Public Health (NIPH) for generating the high-quality genomic data for MoBa. This research is part of the HARVEST collaboration, supported by the Research Council of Norway [#229624]. We also thank the NORMENT Centre for providing genotype data, funded by the Research Council of Norway [#223273], South East Norway Health Authorities and Stiftelsen Kristian Gerhard Jebsen, and in collaboration with deCODE Genetics. We further thank the Center for Diabetes Research, the University of Bergen for providing genotype data and performing quality control and imputation of the data funded by the ERC AdG project SELECTionPREDISPOSED, Stiftelsen Kristian Gerhard Jebsen, Trond Mohn Foundation, the Research Council of Norway, the Novo Nordisk Foundation, the University of Bergen, and the Western Norway Health Authorities. This work was supported by grants to S.J. from Helse Vest’s Open Research Grant [#912250 and F-12144], the Novo Nordisk Foundation [NNF25OC0105451] and the Research Council of Norway [#315599].

BIGCS was supported by the National Natural Science Foundation of China [82430106, 82461160320, 82273642, 82574110].

## Author Contributions

S.L. has contributed to the main clustering analysis, data curation and statistical analyses for EFSOCH, MCS and JECS, follow-up analysis, data interpretation, visualisation and manuscript drafting. N.F.B. has performed the data curation and statistical analyses for MoBa. J.F. has contributed to the data curation and statistical analyses for BIGCS. B.G.N. has contributed to the clustering analysis, data curation and statistical analyses for EFSOCH and MCS. A.J., M.V. and R.N.B. have contributed to the methodology and data interpretation. K.S.R has contributed to the follow-up analysis of sex hormone-related clusters. J.H, S.J. and X.Q. have contributed to the funding acquisition and supervision. R.M.F. has contributed to the conceptualisation, funding acquisition, methodology, data interpretation, manuscript drafting and supervision. All authors have contributed to the manuscript review and editing.

## Data availability

Summary statistics from EFSOCH are available on request. Researchers interested in accessing the individual-level data are expected to send a reasonable request by sending an email to the Exeter Clinical Research Facility at.

Data from MoBa used in this study are managed by the Norwegian Institute of public health and can be made available to researchers, provided approval from the Regional Committees for Medical and Health Research Ethics (REC), compliance with the EU General Data Protection Regulation (GDPR) and approval from the data owners. The consent given by the participants does not open for storage of data on an individual level in repositories or journals.

Researchers who want access to data sets for replication should apply through https://helsedata.no/. Access to data sets requires approval from the Regional Committee for Medical and Health Research Ethics in Norway and an agreement with MoBa. Summary statistics from MoBa on childhood height and BMI are available in Zenodo (10.5281/zenodo.23210695) and (10.5281/zenodo.19608167).

Researchers who are interested in collaborating with the BIGCS group are welcome to contact them via email at.

## Code availability

Analysis code is available from https://github.com/Shuhe-Li/birth-weight-clustering.

