## Supplementary Figures for "Genetic clustering links birth weight-associated loci to distinct childhood growth patterns and later-life cardiometabolic diseases"

**Supplementary Figure 1. Heatmap of 5 birth weight clusters with 29 anthropometric or metabolic traits (A) and 213 birth weight-associated variants (B) identified by the bNMF clustering algorithm.** Each row corresponds to a trait or variant, and each column corresponds to a cluster. Activity refers to the cluster weight generated by the bNMF algorithm.

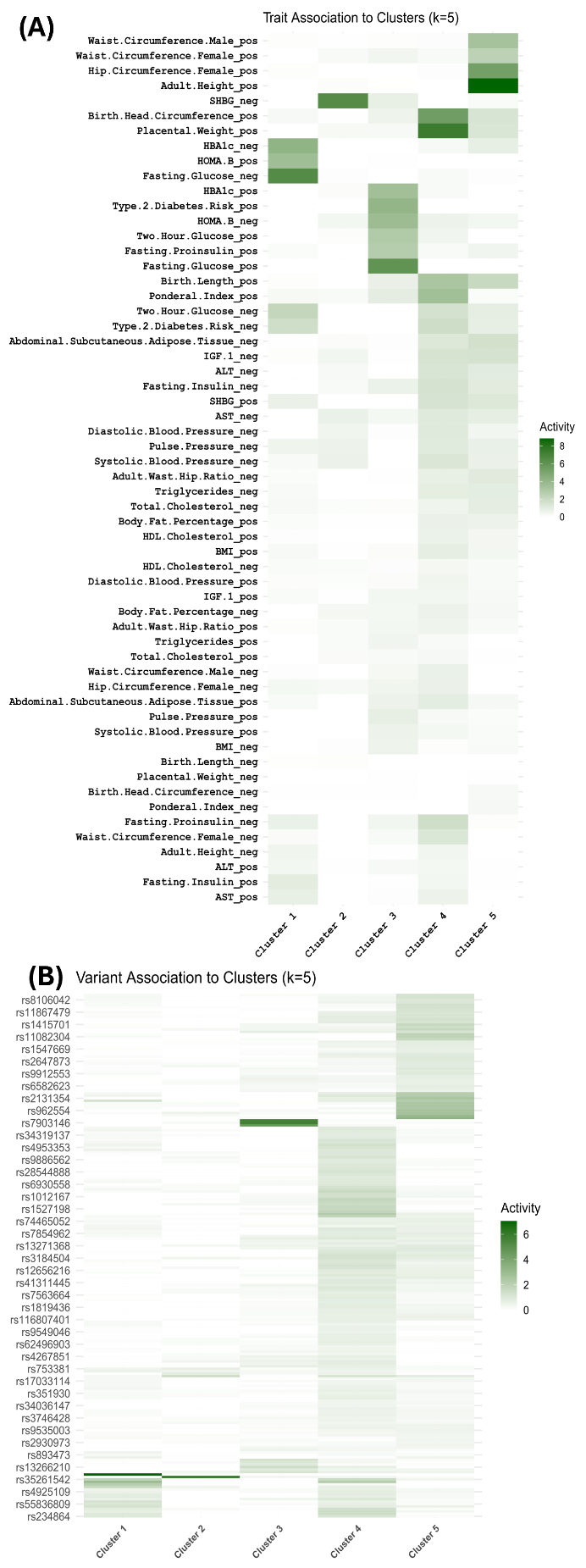

**Supplementary Figure 2. Heatmap of K-means clustering with 29 anthropometric or metabolic traits for K=4 (A) and K=5 (B).** Each row corresponds to a trait, and each column corresponds to a cluster. Centroid values for each cluster were scaled by the maximum absolute centroid value within each cluster to a range of [-1, 1]. The colour intensity represents the relative trait association: red represents trait enrichment (Z-score > 0), and blue indicates trait depletion (Z-score < 0).

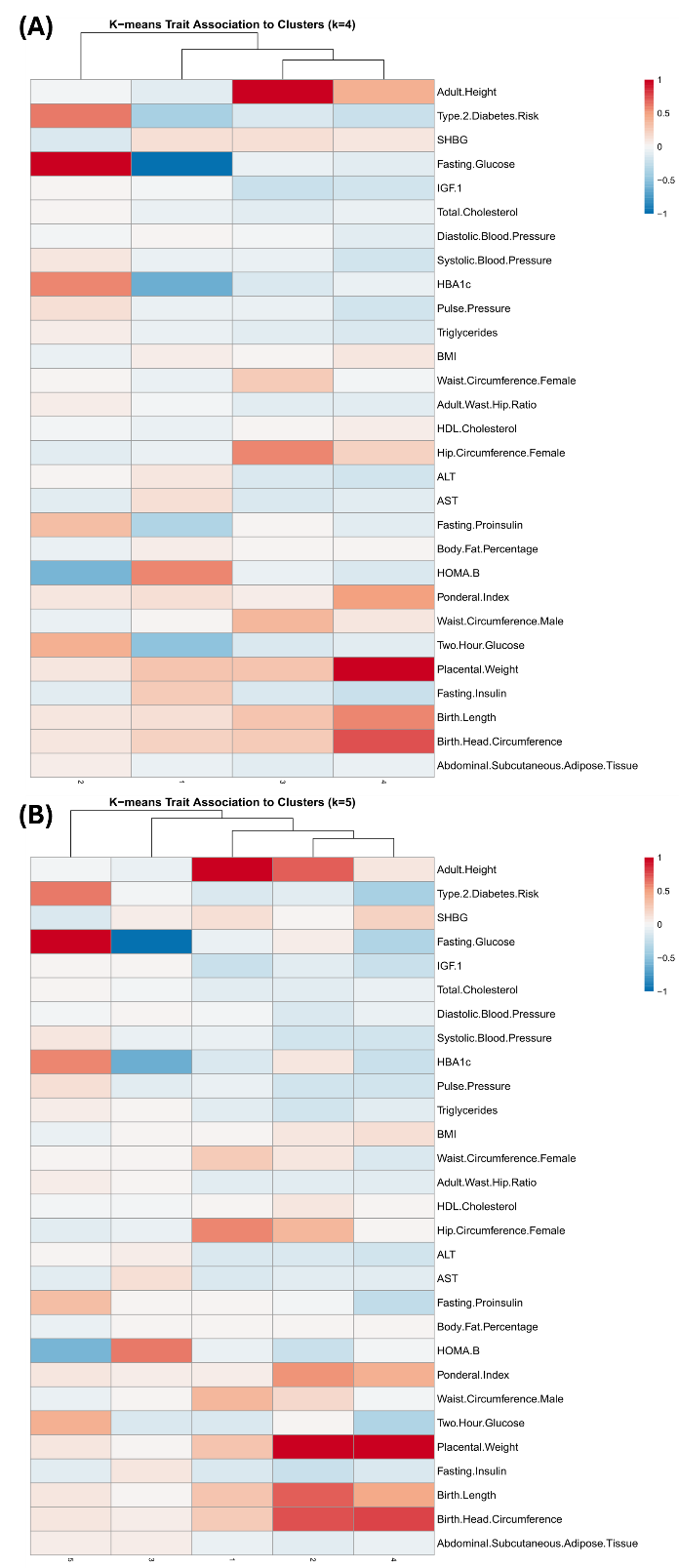

**Supplementary Figure 3. Associations between individual-level partitioned polygenic scores (pPS) for birth weight clusters and neonatal anthropometric traits in the Exeter Family Study of Childhood Health (EFSOCH) study (N=167 to 615).** Linear regression models between cluster pPS and neonatal anthropometric traits were adjusted for fetal sex, gestational age, batch information and the first five children’s ancestry principal components. Each dot represents 1SD change in the outcome per 1SD higher pPS, and error bars represent the 95% confidence intervals (CI).

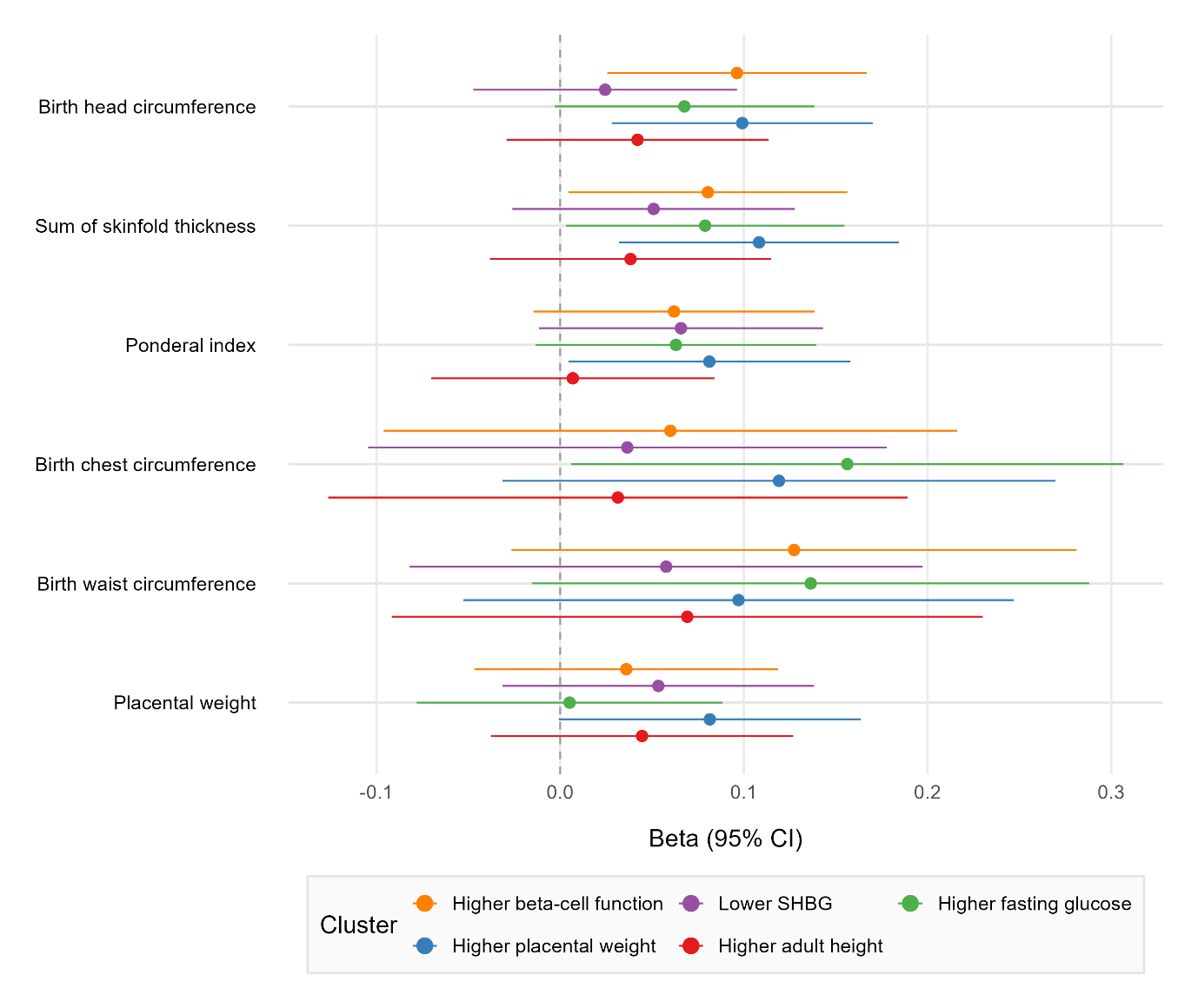

**Supplementary Figure 4. Associations between adjusted fetal and maternal individual-level partitioned polygenic scores (pPS) for birth weight clusters and birth weight.** Both fetal and maternal cluster pPS were calculated in mother-child duos in EFSOCH (N=605), MCS (N=4,796) and MoBa (N=47,153). Linear regression models for birth weight were adjusted for both fetal and maternal cluster pPS, fetal sex, gestational age, batch information (if applicable), and the first five ancestry principal components of mothers and children. Each dot represents 1SD change in birth weight (defined within each cohort) per 1SD higher pPS, and error bars represent the 95% confidence intervals (CI).
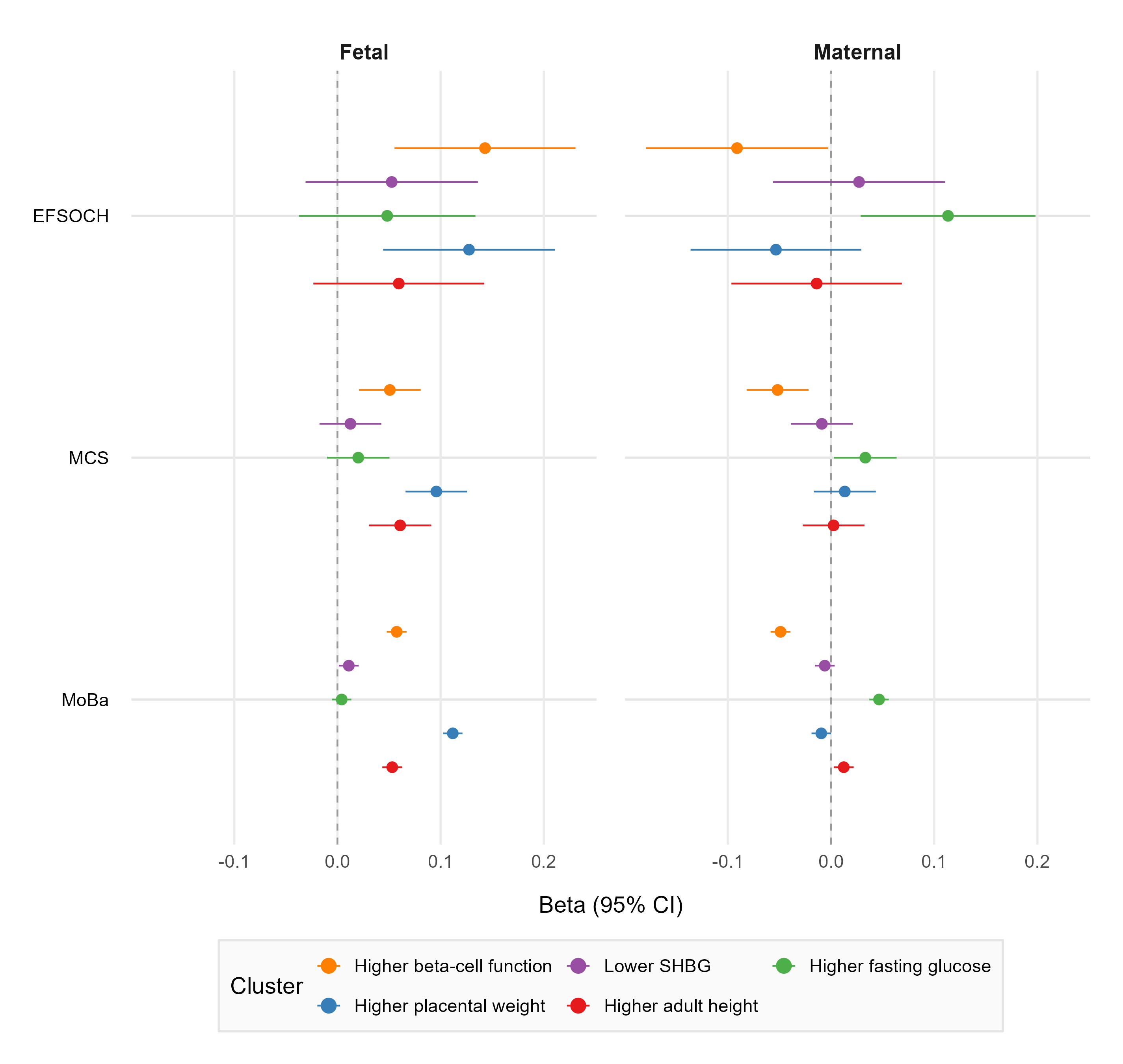

**Supplementary Figure 5. Associations between unweighted individual-level partitioned polygenic scores (pPS) for birth weight clusters and anthropometric measurements.** Results are shown for EFSOCH (age 0-2 years), MCS (age 0-14 years), MoBa (age 0-8 years), and BIGCS (age 0-3 years), with y-axis maximum value varying by cohort. Unweighted cluster pPS were calculated as the sum of effect-allele dosages across variants with equal weights of 1. Linear regression models between cluster pPS and anthropometric outcomes were adjusted for fetal sex, age at measurement, batch information (if applicable) and the first five children’s ancestry principal components. Each dot represents 1SD change in the outcome per 1SD higher pPS, and error bars represent the 95% confidence intervals (CI).

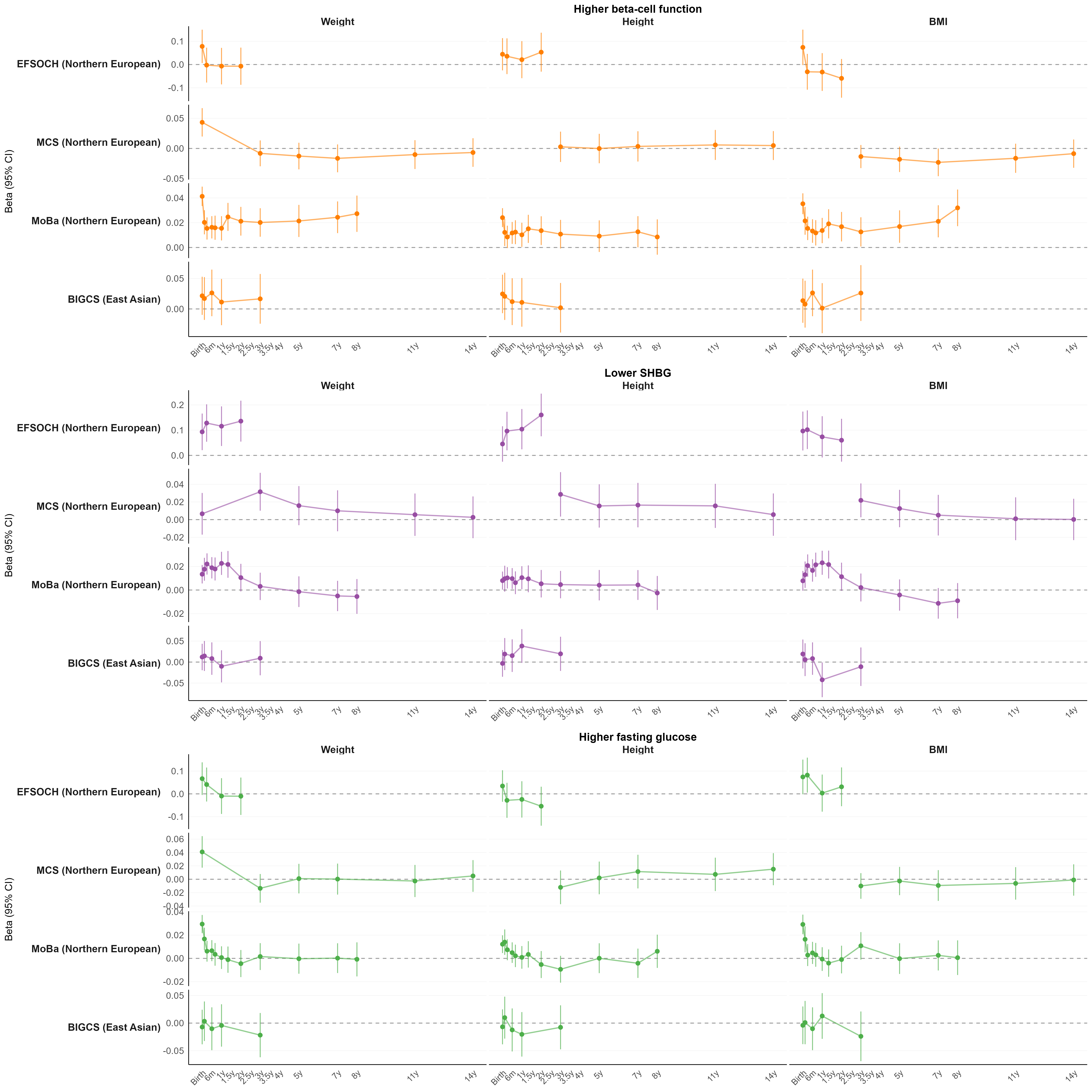

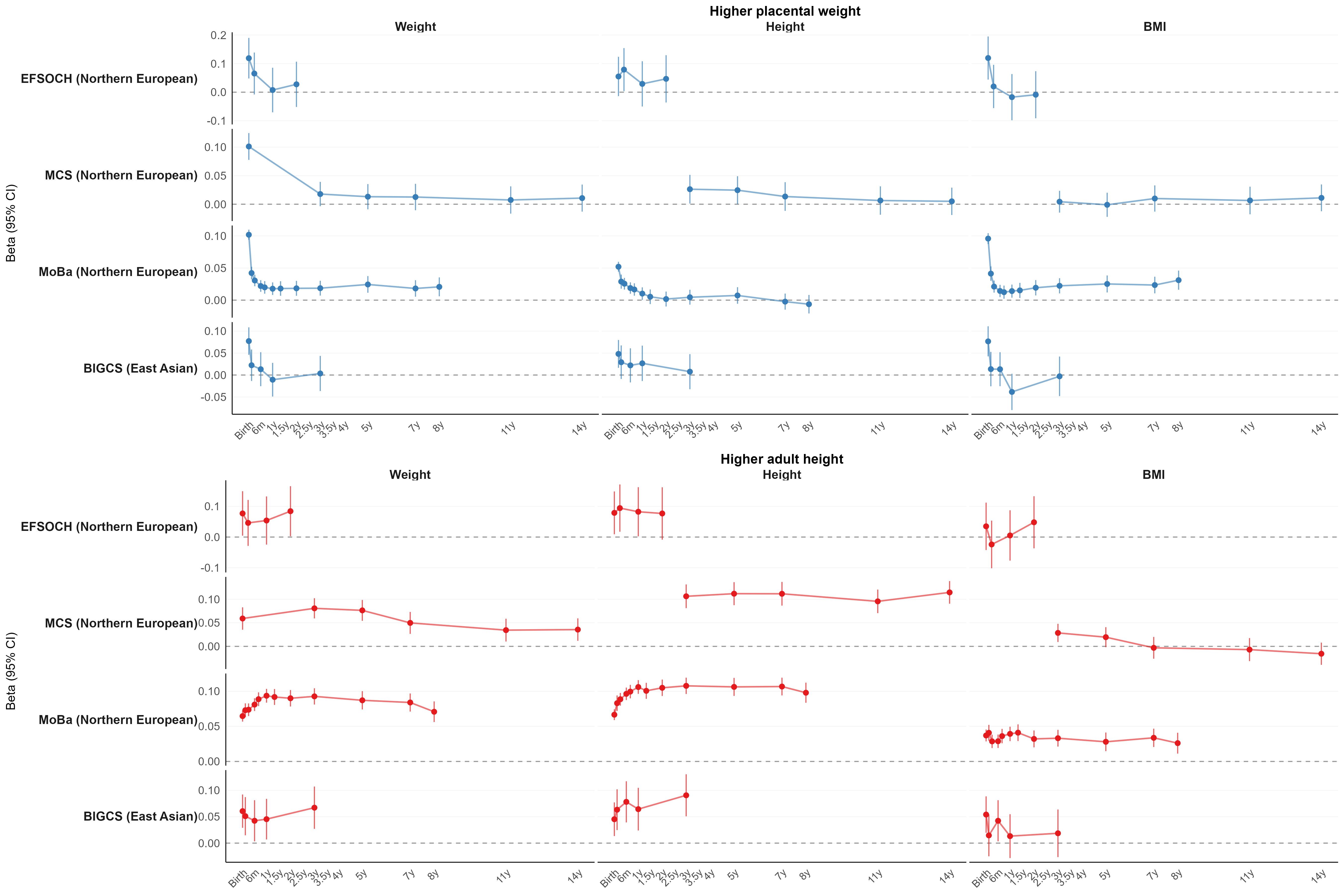

**Supplementary Figure 6. Sensitivity analyses using different thresholds for variant inclusion (top 10% and 20%) for birth weight clusters in the Norwegian Mother, Father and Child Cohort Study (MoBa).** For each cluster, different thresholds of variant-cluster weight rankings (i.e. top 10% represented by 107 variant–cluster assignments, and top 20% represented by 213 variant–cluster assignments) were selected to form partitioned polygenic scores (pPS), in comparison to the main analysis (i.e. top 5% represented by 54 variant–cluster assignments). Linear regression models between cluster pPS and anthropometric outcomes were adjusted for fetal sex, age, batch information and the first five children’s ancestry principal components. Each dot represents 1SD change in the outcome per 1SD higher pPS, and error bars represent the 95% confidence intervals (CI).

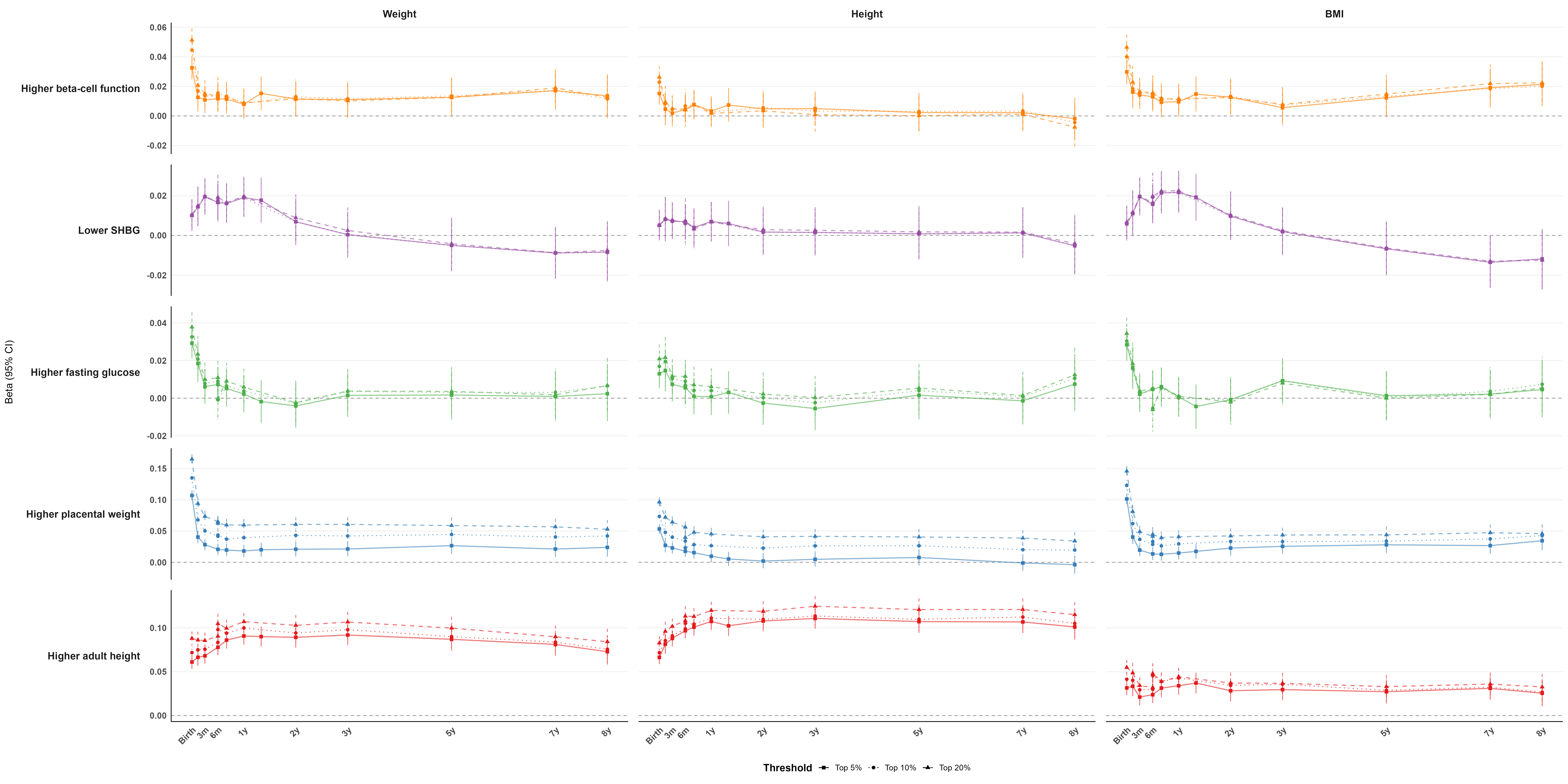

**Supplementary Figure 7. Associations between individual-level partitioned polygenic scores (pPS) for birth weight clusters and anthropometric traits (0 – 2 years) in the Exeter Family Study of Childhood Health (EFSOCH) study stratified by sex.** Linear regression models between cluster pPS and anthropometric outcomes were adjusted for age, batch information and the first five children’s ancestry principal components. Each dot represents 1SD change in the outcome per 1SD higher pPS, and error bars represent the 95% confidence intervals (CI). The number of SNPs used to construct each pPS is shown in parentheses.

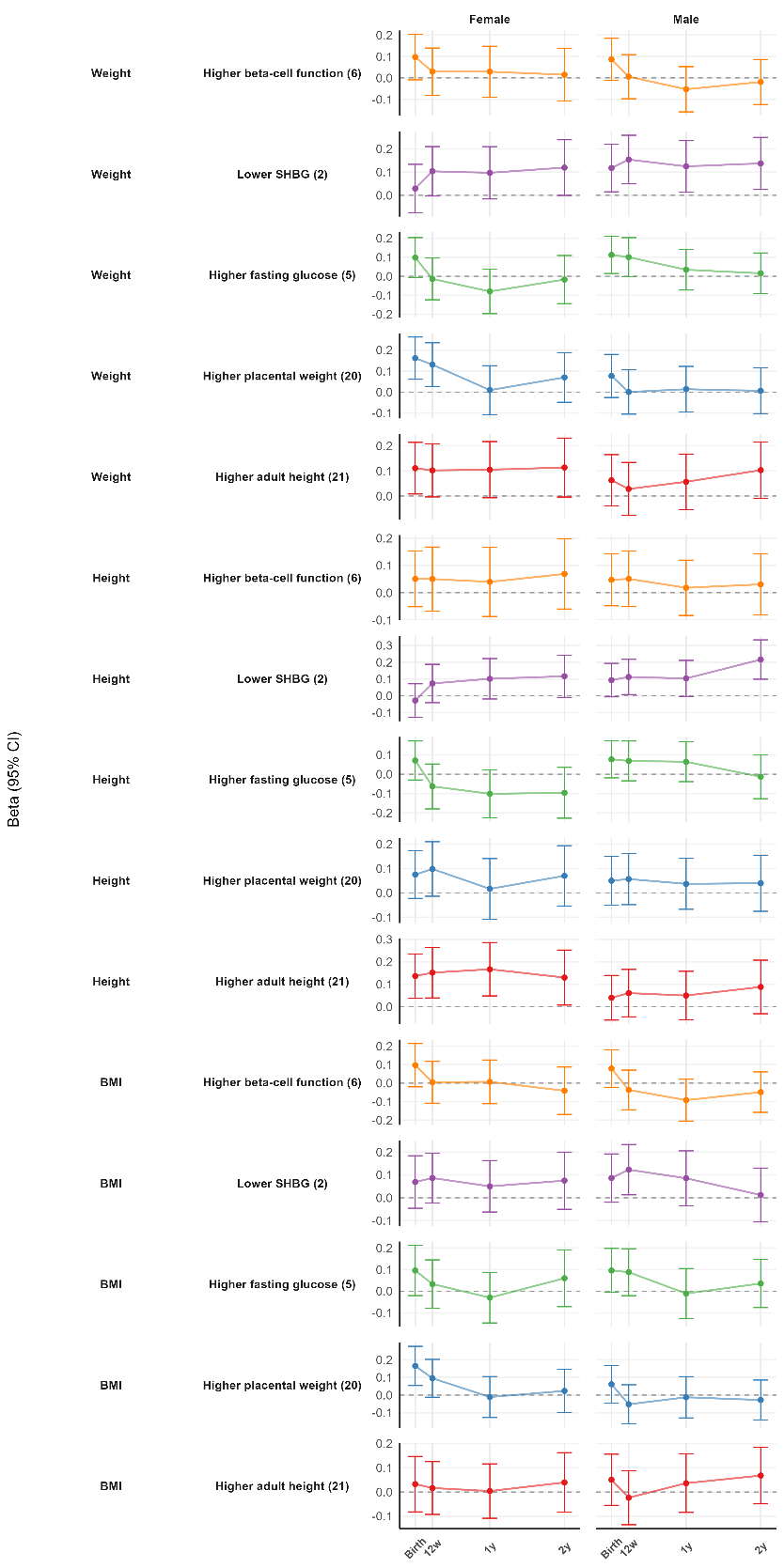

**Supplementary Figure 8. Associations between individual-level partitioned polygenic scores (pPS) for birth weight clusters and anthropometric traits (0 – 14 years) in the Millennium Cohort Study (MCS) stratified by sex.** Linear regression models between cluster pPS and anthropometric outcomes were adjusted for age and the first five children’s ancestry principal components. Each dot represents 1SD change in the outcome per 1SD higher pPS, and error bars represent the 95% confidence intervals (CI). The number of SNPs used to construct each pPS is shown in parentheses.

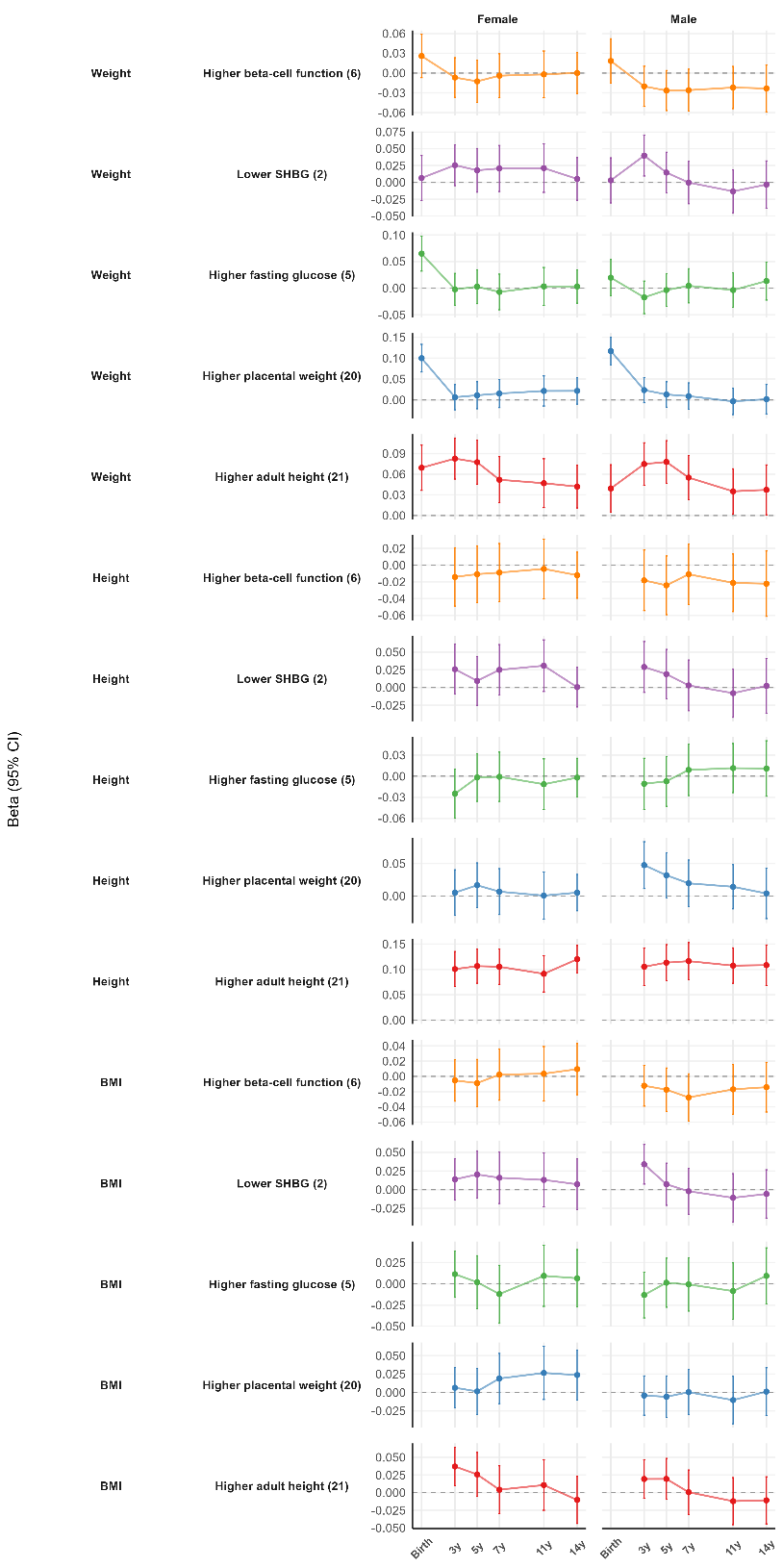

**Supplementary Figure 9. Associations between individual-level partitioned polygenic scores (pPS) for birth weight clusters and anthropometric traits (0 – 8 years) in the Norwegian Mother, Father and Child Cohort Study (MoBa) stratified by sex.** Linear regression models between cluster pPS and anthropometric outcomes were adjusted for age, batch information and the first five children’s ancestry principal components. Each dot represents 1SD change in the outcome per 1SD higher pPS, and error bars represent the 95% confidence intervals (CI). The number of SNPs used to construct each pPS is shown in parentheses.

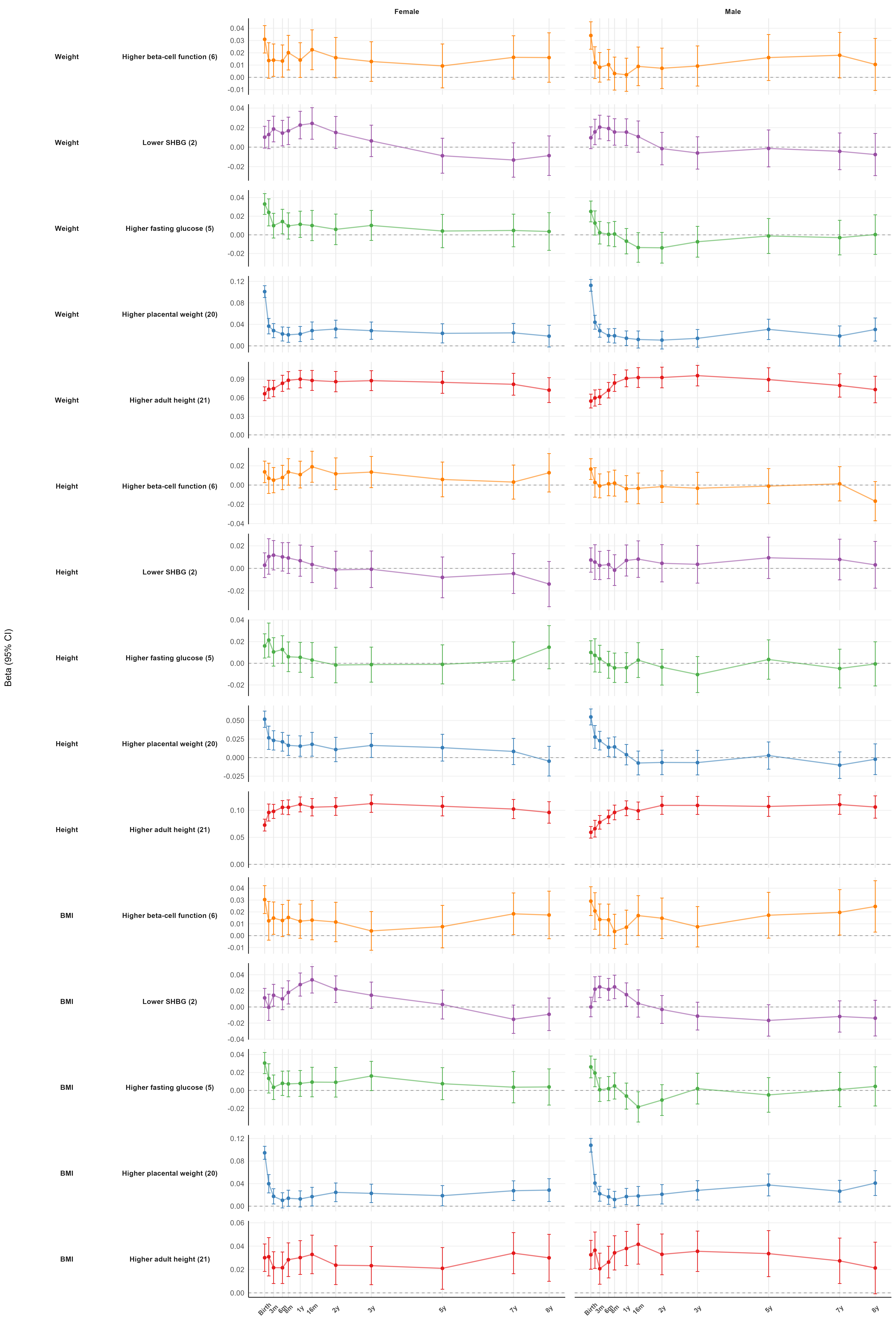

**Supplementary Figure 10. Associations between individual-level partitioned polygenic scores (pPS) for birth weight clusters and anthropometric traits (0 – 3 years) in the Born in Guangzhou Cohort Study (BIGCS) stratified by sex.** Linear regression models between cluster pPS and anthropometric outcomes were adjusted for age and the first five children’s ancestry principal components. Each dot represents 1SD change in the outcome per 1SD higher pPS, and error bars represent the 95% confidence intervals (CI). The number of SNPs used to construct each pPS is shown in parentheses.

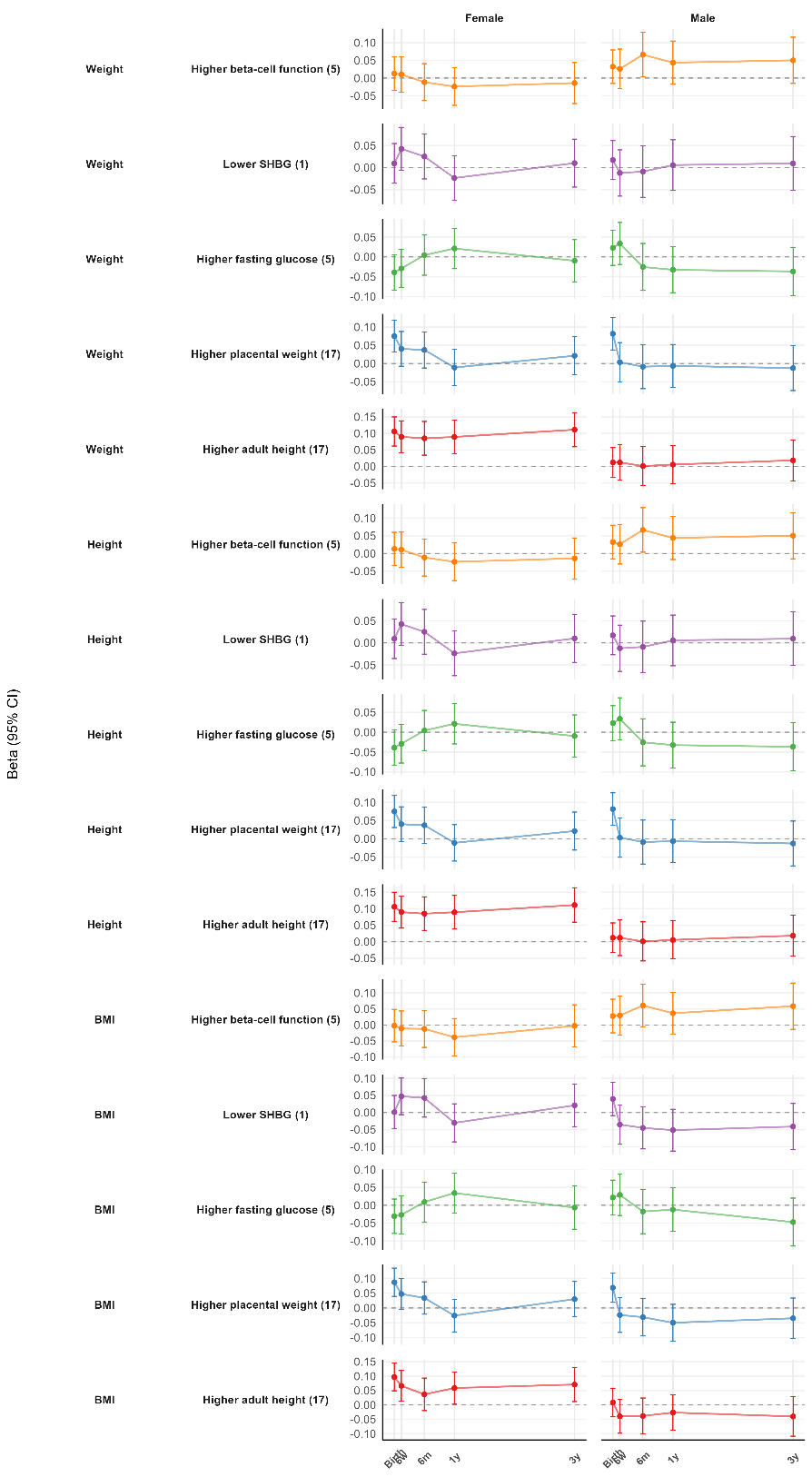

**Supplementary Figure 11. Associations between summary-level partitioned polygenic scores (pPS) for birth weight clusters and puberty height growth phenotypes.** Outcomes include: (i) the take-off phase of the puberty growth spurt (height at age 10 in girls and 12 in boys); (ii) total puberty growth (height gain between age 8 and 18 years); (iii) late puberty growth (height gain between age 14 and 18 years); (iv) size (a positive value if an individual is taller, a negative value if an individual is shorter), (v) timing (a positive value if an individual enters the growth spurt later, a negative value if an individual enters the growth spurt earlier), and (vi) intensity (a positive value if an individual grows faster, a negative value if an individual grows slower), derived from the Super-Imposition by Translation and Rotation (SITAR) longitudinal models. Each dot and error bar represents the coefficients and 95% confidence intervals (CI) from meta-analyses of GWAS summary statistics.

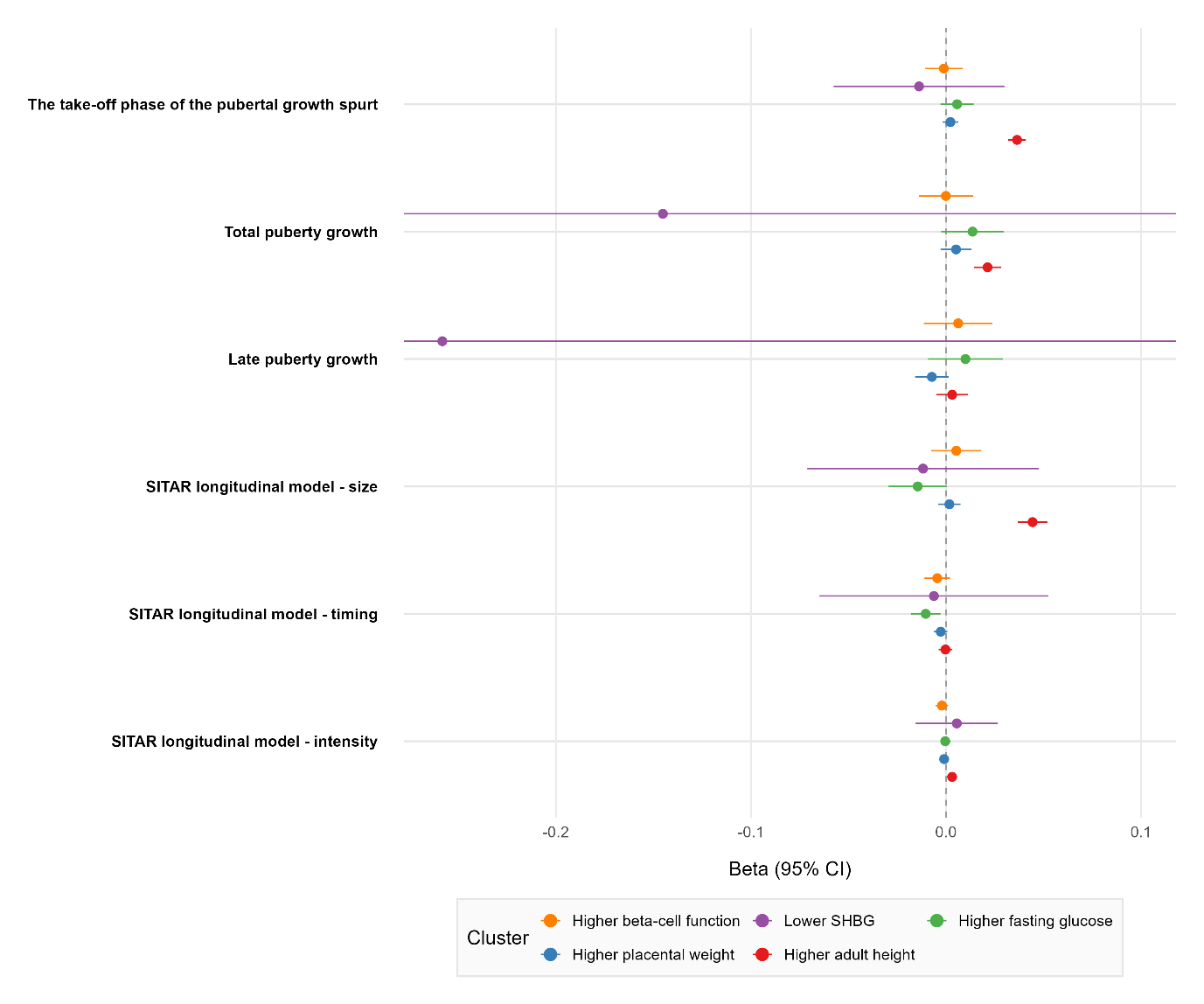

**Supplementary Figure 12. Post-hoc analyses of the birth weight (BW) lower-SHBG cluster.** (A) Associations between summary-level partitioned polygenic scores (pPS) for the lower-SHBG cluster and sex hormone-related traits. Each dot and error bar represents the coefficient and 95% confidence interval (CI) from meta-analyses of GWAS summary statistics. For estradiol, $\beta$represents the change in log odds of having a measurable concentration at or above the assay’s lower limit of detection in men. (B) The table shows results of lookup using the two SNPs in this cluster, based on summary statistics from the BMI-unadjusted SHBG, total and bioavailable testosterone (BioT), and estradiol GWAS. (C) Linkage disequilibrium (LD) matrix for variants included in the BW lower-SHBG cluster (rs78378222 and rs4511593) and cis-*SHBG* variants (rs6258 and rs1799941). Pairwise LD between SNPs was calculated as squared correlation coefficients (r²) using the European population reference panel; darker colours suggest stronger LD.

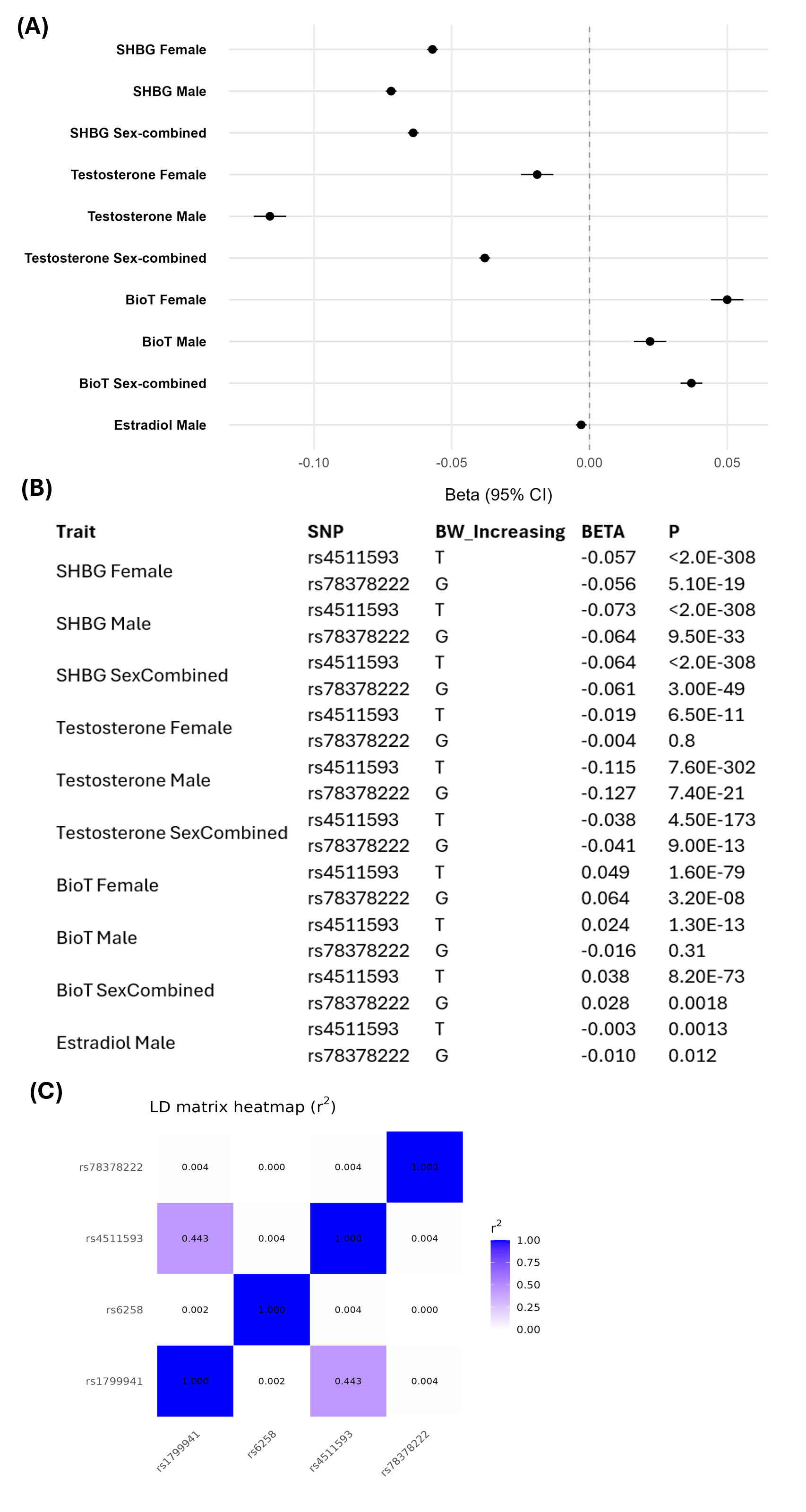

**Supplementary Figure 13. Associations between individual-level polygenic scores (PS) for the sex hormone variants and anthropometric measurements in European cohorts.** Results are shown for EFSOCH (age 0-2 years), MCS (age 0-14 years), and MoBa (age 0-8 years), with y-axis maximum value varying by cohort. Each PS was aligned to the hormone-decreasing allele, thus a higher PS reflects a higher genetic predisposition to lower SHBG/testosterone. Linear regression models between stringent and cis-SHBG PS and anthropometric outcomes were adjusted for fetal sex, age at measurement, batch information (if applicable) and the first five children’s ancestry principal components. For sex-specific SHBG/testosterone PS, all covariates except sex were adjusted. The SHBG and testosterone sex-combined estimates were pooled from the estimates of the corresponding female- and male-specific SHBG/testosterone PS, using inverse-variance weighted fixed-effect meta-analysis. Each dot represents 1SD change in the outcome per 1SD higher PS, and error bars represent the 95% confidence intervals (CI).

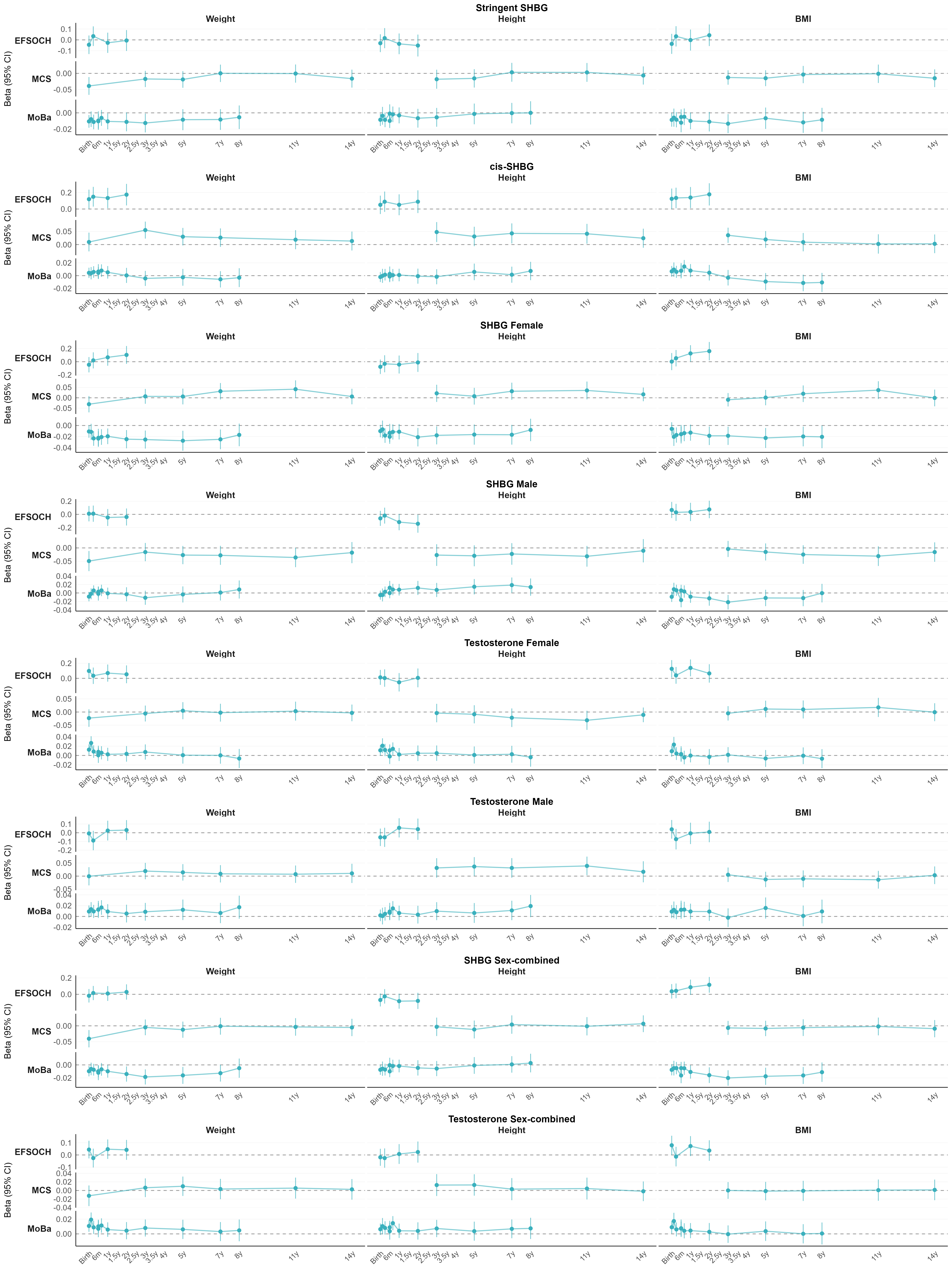

**Supplementary Figure 14. Sensitivity analysis between individual-level partitioned polygenic scores (pPS) for the higher beta-cell function cluster (excluding rs76895963, *CCND2*) and BMI from birth to age 8 years in the Norwegian Mother, Father and Child Cohort Study (MoBa).** Linear regression models between cluster pPS and anthropometric outcomes were adjusted for fetal sex, age, batch information and the first five children’s ancestry principal components. Each dot represents 1SD change in the outcome per 1SD higher pPS, and error bars represent the 95% confidence intervals (CI). The number of SNPs used to construct the pPS is shown in parentheses.

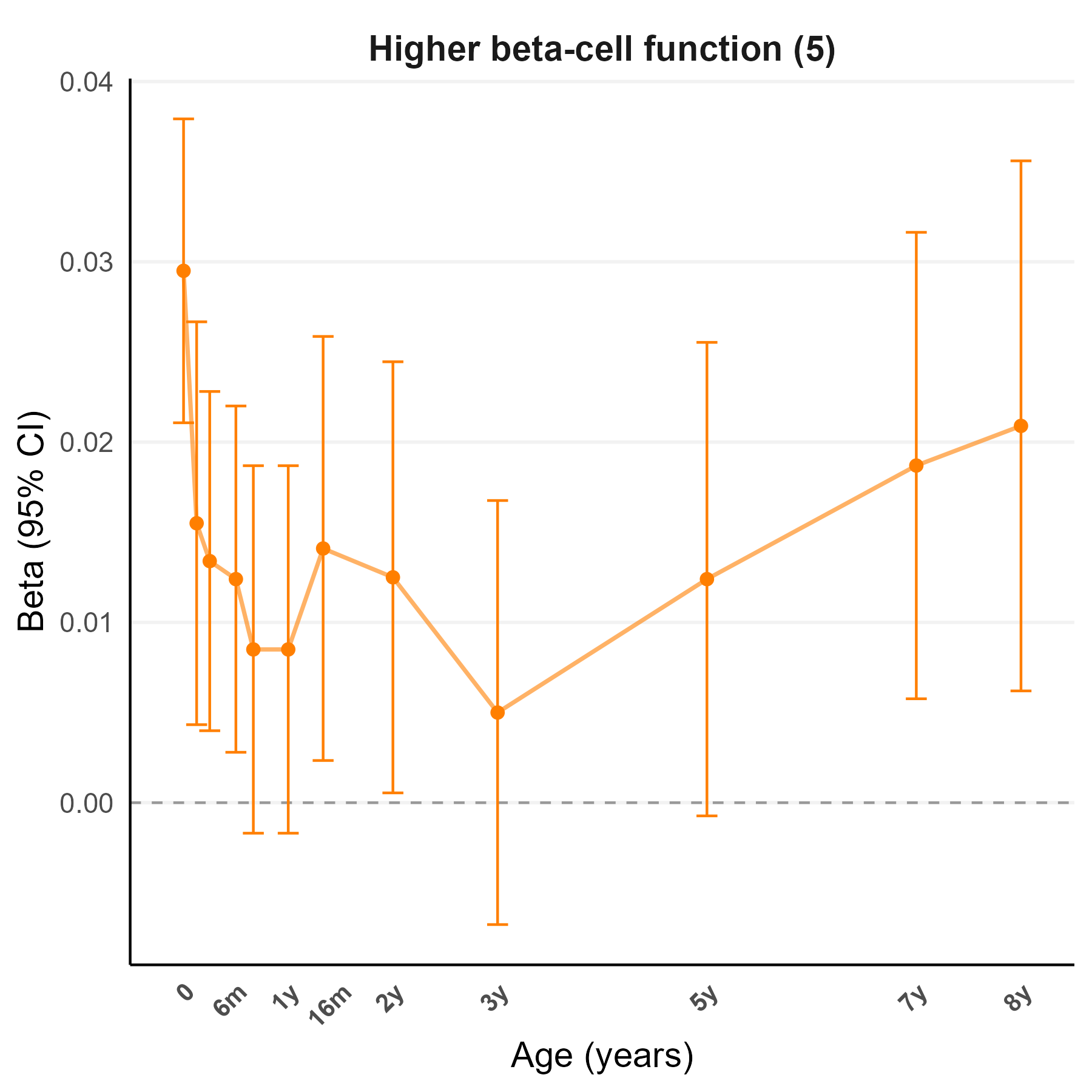

**Supplementary Figure 15. Study workflow.** A total of 268 birth weight-associated variants identified in fetal and maternal GWAS by Juliusdottir et al. (2021) were included. BW, birth weight.

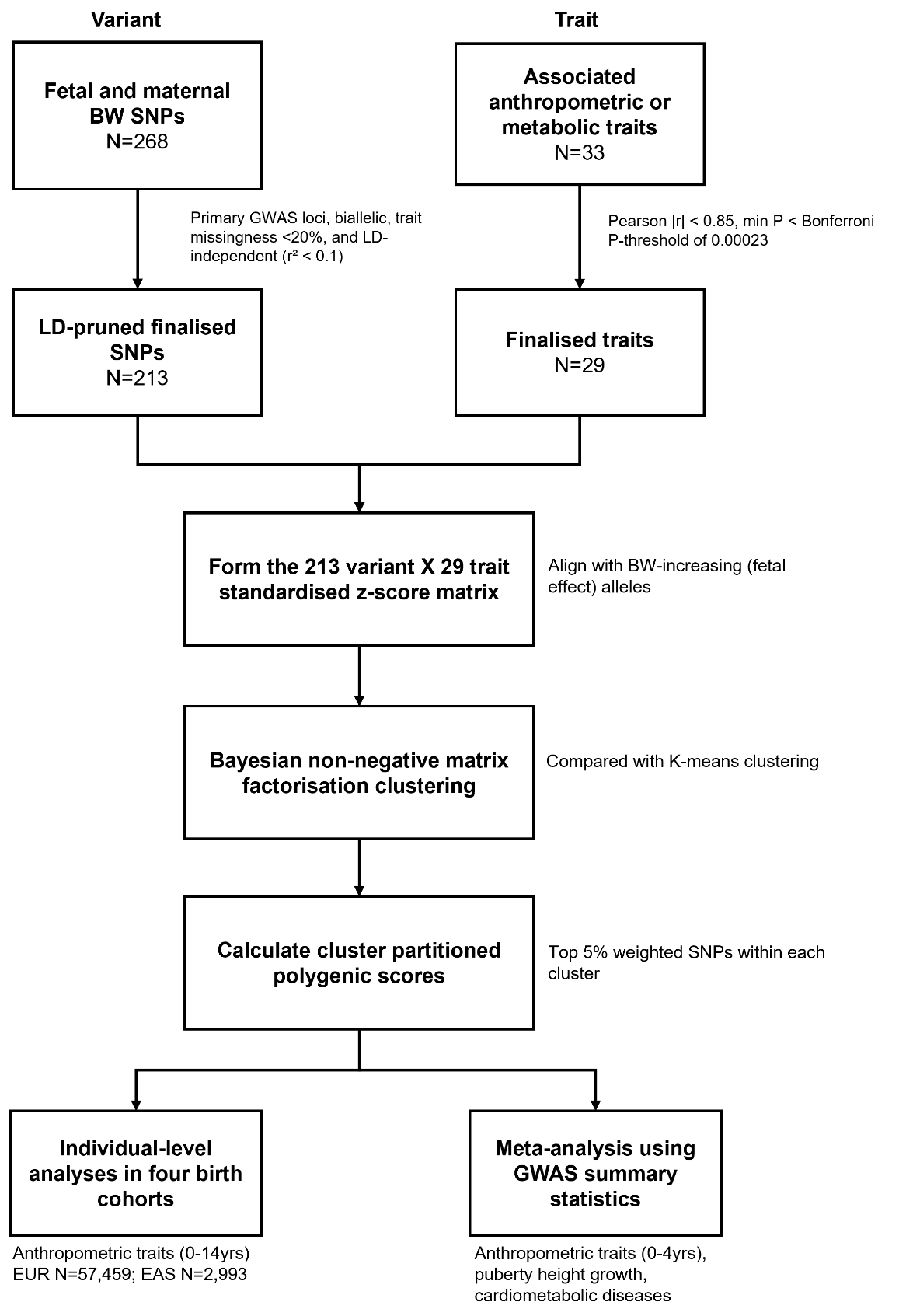

**Supplementary Figure 16. Flowchart of the steps of inclusion and exclusion in the Exeter Family Study of Childhood Health (EFSOCH) study.**

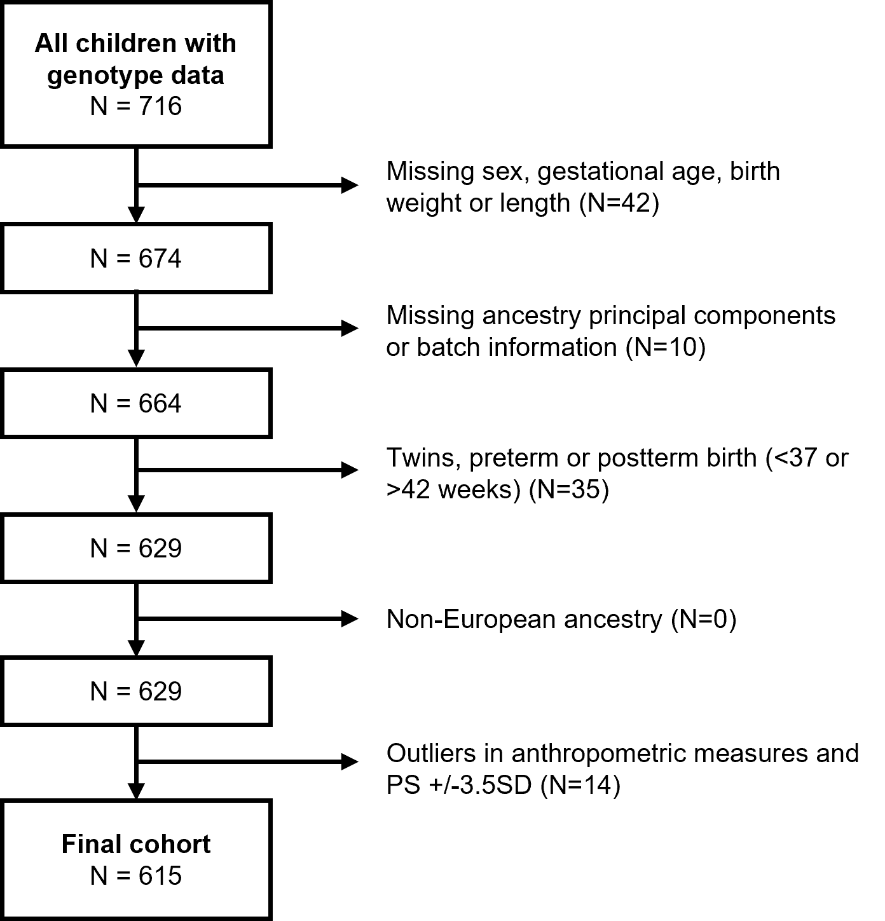

**Supplementary Figure 17. Flowchart of the steps of inclusion and exclusion in the Millennium Cohort Study (MCS).**

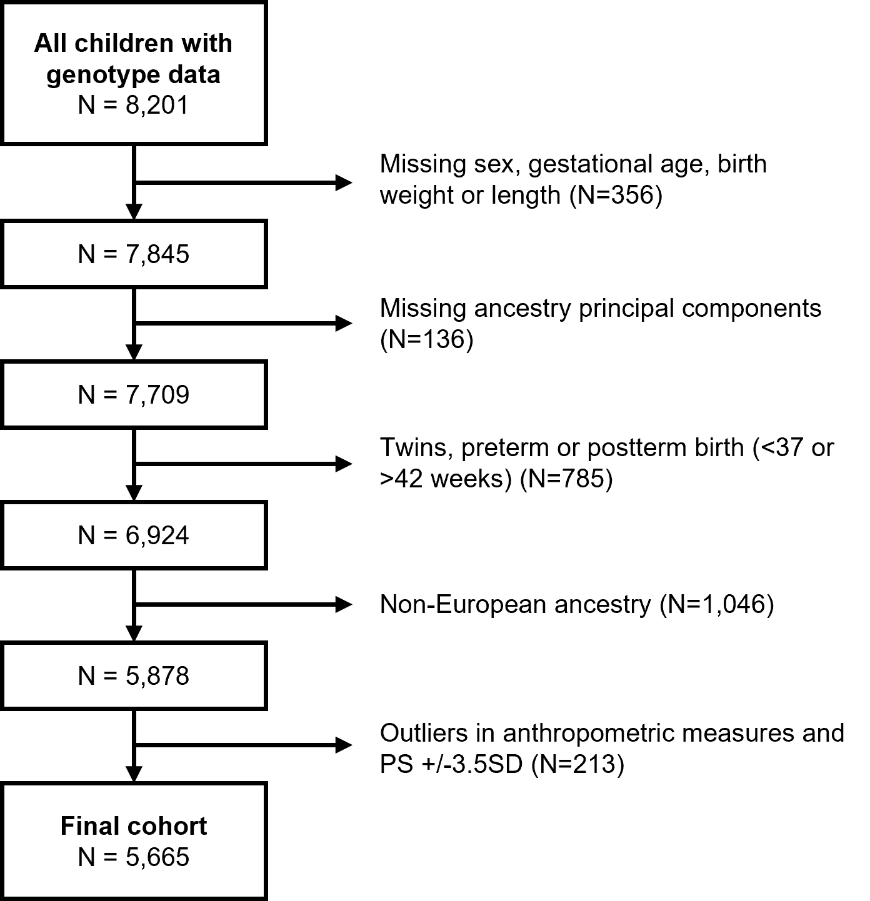

**Supplementary Figure 18. Flowchart of the steps of inclusion and exclusion in the Norwegian Mother, Father and Child Cohort Study (MoBa).**

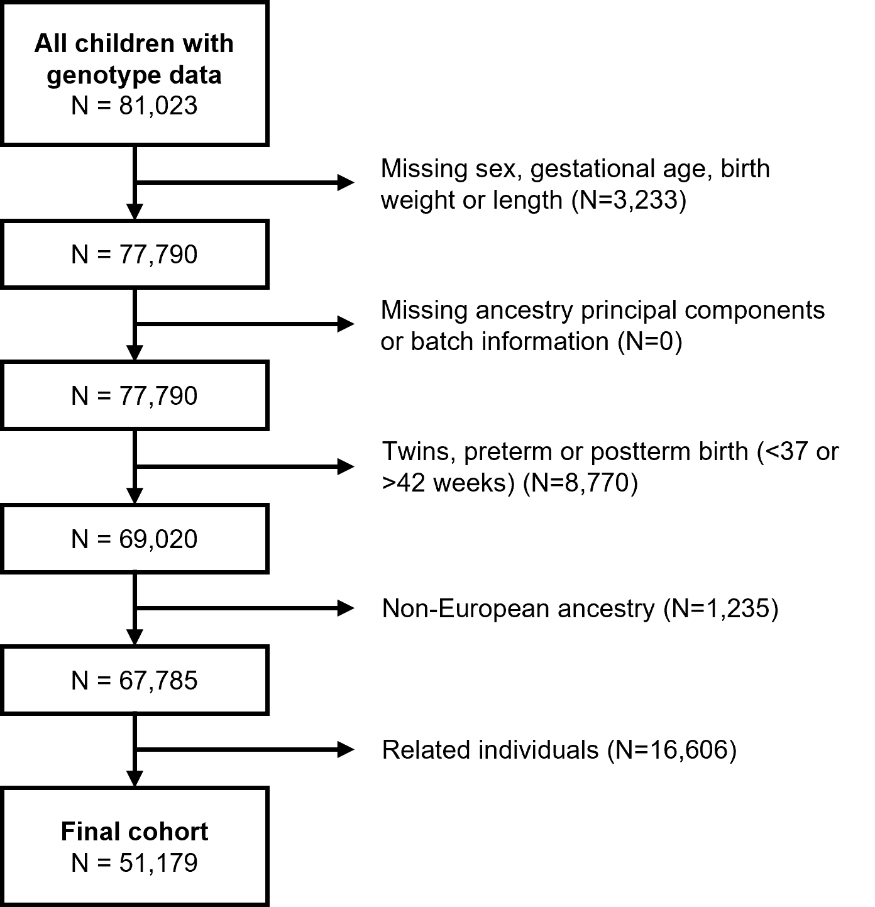

**Supplementary Figure 19. Flowchart of the steps of inclusion and exclusion in the Born in Guangzhou Cohort Study (BIGCS).**

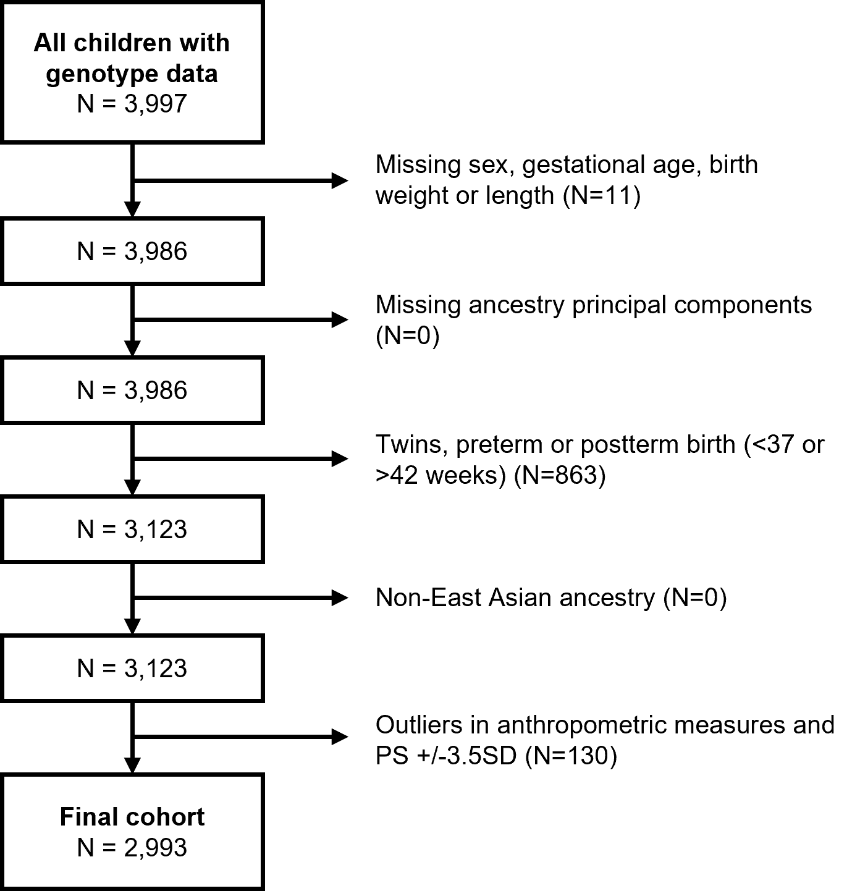
